# Reproducible Multidomain Harmonization Framework for AI/ML-Ready Real-World Oncology Data: Pipeline Development, Stage-Concordance Measurement, and Treatment Pattern Analysis in Early-Stage Breast Cancer

**DOI:** 10.64898/2026.12.03.26369596

**Authors:** Arsh Shah, Winnie Lau, Rou-Zhen Chen, Sheenu Chandwani, Michael R. Rossi, Shipra Gandhi, Madison Canning, Ravi B. Parikh, Paramita Chatterjee

## Abstract

**Background and Purpose:** Electronic health record (EHR)-derived real-world data (RWD) can characterize breast cancer treatment across US practice settings but require solving incomplete staging and biomarker documentation, ambiguous treatment intent and stage-treatment discordance. We developed a reproducible harmonization framework yielding artificial intelligence/machine learning (AI/ML)-ready cohort infrastructure.

**Materials and Methods:** A seven-step pipeline was applied to structured EHR data from 942,124 RWD360® patients; the primary cohort comprised 272,925 early-stage patients with defined molecular subtype. A composite recurrence endpoint (v3: staging progression, therapy-sequence signals, metastatic-intent drug proxy) was paired with an upper-bound sensitivity analysis (v4: adding all-cause death). Kaplan–Meier and Fine-Gray competing-risks models were applied.

**Results:** Five-year v3 (primary proxy) recurrence was 2.1% in hormone receptor-positive/HER2-negative (HR+/HER2−), 3.4% in HER2+ and 4.2% in triple-negative breast cancer (TNBC); v4 upper-bound estimates were 8.9%, 10.4% and 17.8%. Excluding events identified only by late radiation lowered the HR+/HER2− estimate to 1.6% without weakening the nodal association. In HR+/HER2− disease, node-positive status had a subdistribution hazard ratio of 2.793 (95% confidence interval 2.627–2.970), directionally consistent with Early Breast Cancer Trialists’ Collaborative Group data. In the medication-defined cohort, pembrolizumab-containing therapy was observed in 17.9% of TNBC and CDK4/6 inhibitor use in 1.7% of aromatase inhibitor-treated HR+/HER2− patients. Stage-concordance screening identified stage discordance in 46.1% (252/547) of palbociclib/ribociclib-screened patients in the data provider’s metastatic line-of-therapy cohort and 34.8% (342/984) in the medication-defined screen.

**Conclusions:** A reproducible multidomain harmonization framework and stage-concordance methodology provide a reusable template for real-world oncology data studies and machine-learning integration.

**Highlights:**

- A reproducible pipeline harmonized structured EHR data from 942,124 patients with breast cancer into AI/ML-ready features.
- A recurrence endpoint built from structured fields alone gave 5-year rates of 2.1% (HR+/HER2−), 3.4% (HER2+) and 4.2% (TNBC).
- Node-positive HR+/HER2− disease had a higher recurrence hazard (SHR 2.793), directionally consistent with trial data.
- Among palbociclib or ribociclib users recorded as early-stage, 34.8% to 46.1% were flagged as stage-discordant.

## 1. Introduction

Breast cancer treatment has evolved rapidly in recent years, with increasing options for human epidermal growth factor receptor 2 (HER2)-directed therapy, expansion of cyclin-dependent kinase 4/6 (CDK4/6) inhibitor use to both early-stage and metastatic hormone receptor-positive (HR+) disease, standardization of immune checkpoint inhibitors for triple-negative breast cancer (TNBC), and response-directed adjuvant therapy such as capecitabine.^1–7^ Clinical trial populations continue to underrepresent racial and ethnic minority and lower-income patients, and trials are less often available in rural areas, so trial results may not generalize to community practice.^8–10^ Real-world data (RWD) from electronic health records (EHR) can capture a more heterogeneous, community-reflective breast cancer population, but large-scale collection from heterogeneous EHR systems is challenging: disease progression, treatment response and the rationale for treatment discontinuation or dose change exist only in unstructured fields, while stage, histology, tumor biomarkers and oral anticancer medications undergo substantial augmentation through EHR curation.

This study uses native structured EHR fields only to construct a recurrence endpoint, which requires a version-controlled harmonization pipeline, internally evaluated composite endpoints, modular feature engineering, stage-concordance screening that prevents stage-discordant patients from corrupting training labels, and a denominator separating population-level prevalence from therapy-engaged analytic subsets.

We applied this framework to the RWD360^®^ Breast Cancer dataset, translating native structured EHR infrastructure into standardized, AI/ML-ready analytical outputs, with three aims:

i) develop and document a reproducible multidomain clinical data framework, including a modular feature architecture for downstream machine learning (ML) integration
ii) derive standardized treatment-exposure and recurrence features, including a composite recurrence endpoint evaluated through iterative signal expansion and competing-risks sensitivity analysis
iii) assess framework outputs through treatment patterns, recurrence behavior, stage-concordance screening, and external clinical contextualization

Secondary objectives included Cox modeling of recurrence predictors and real-world adoption of recently approved therapies.

## 2. Materials and Methods

### 2.1 Study Design & Data Source

The RWD360^®^ Breast Cancer dataset is a US-based, de-identified, longitudinal patient-level real-world dataset from the ConcertAI oncology network that contains all native structured data from oncology-focused EHR, integrated with administrative claims and refreshed monthly. In Denominator A, index diagnoses span 1948 to July 2025, with 68.9% in 2015 or later. Mortality information is supplemented from the Social Security Administration Death Master File, third-party obituary, and private claims data. Disease progression, treatment response, and reasons for treatment discontinuation exist only in unstructured documentation, so this study works within the structured-EHR layer (structured fields only) and reconstructs the recurrence endpoint. Sex was taken from the data source’s single patient-level gender field (female, male, unknown or other); sex and gender cannot be distinguished in these data (Table 1).

**Table 1.** Patient clinical characteristics.

| **Characteristic** | **Full Cohort N = 942,124** | **Denom A<br>N = 272,925** | **Medication-defined Cohort<br>N = 183,642** |
|---|---|---|---|
| **Age at diagnosis** |  |  |  |
| Median (IQR), years | 61 (51-68+) | 60 (51-68+) | 61 (51-69+) |
| < 50 years | 21% | 22% | 21% |
| 50-64 years | 35-40% | 37-40% | 38-39% |
| ≥ 65 years | 39-44% | 37-41% | 40-41% |
| **Sex** |  |  |  |
| Female | 99.0% (n=932,894) | 99.3% (n=271,116) | 99.3% (n=182,347) |
| Male | 1.0% (n=9,069) | 0.7% (n=1,777) | 0.7% (n=1,278) |
| Unknown or Other | -- | 0.0% (n=32) | 0.0% (n=17) |
| **Race** |  |  |  |
| White | 70.8% | 70.6% | 71.0% |
| Black or African American | 10.6% | 10.1% | 10.7% |
| Asian | 3.4% | 3.6% | 3.7% |
| Other | 4.6% | 5.0% | -- |
| Unknown / not reported | 9.8% | 9.8% | -- |
| **Hispanic or Latino ethnicity** |  |  |  |
| Not Hispanic or Latino | -- | 58.3% | 57.8% |
| Hispanic or Latino | -- | 4.8% | 4.7% |
| Unknown / not recorded | -- | 36.9% | 37.6% |
| **Molecular subtype** |  |  |  |
| HR+/HER2− | -- | 72.0% (n=196,537) | 73.1% (n=134,231) |
| HER2+ | -- | 16.0% (n=43,562) | 16.1% (n=29,581) |
| TNBC | -- | 12.0% (n=32,826) | 10.8% (n=19,830) |
| **Year of diagnosis** |  |  |  |
| Before 2013 | 28.3% | -- | 11.2% |
| 2013-2017 | 30.2% | -- | 30.3% |
| 2018-2020 | 19.8% | -- | 25.5% |
| 2021+ | 21.8% | -- | 32.9% |

*IQR = interquartile range. Denom A = early-stage patients with defined molecular subtype. Age at diagnosis is calculated from the recorded birth year. In accordance with standard data privacy practices, birth year is masked for patients aged 80 years or older. For these patients the minimum possible age was used (diagnosis year minus 1944, the latest suppressed birth year). The median is therefore accurate to within one year, the lower quartile to within one year, and the upper quartile (marked +) is a lower bound. The 50-64 and 65 or older rows are shown as ranges because patients diagnosed before 2009 with a suppressed birth year may be younger or older than 65; those diagnosed in 2009 or later are all 65 or older. Medication-defined cohort = Denom A patients with a first systemic anti-cancer agent identifiable in the structured medication table, anchored to the initial early-stage diagnosis (Supplementary Section S7). Subtype proportions differ modestly between Denom A and the medication-defined cohort. Race “Other” and “Unknown” are not reported for the medication-defined cohort.*

### 2.2 Study Population & Cohort Definition

Three denominators are used across analyses (Figure 1; eFigure S-LOT1). The full cohort (N = 942,124) encompasses all breast cancer patients in the RWD360^®^ dataset. Denominator A (Denom A; N = 272,925) is restricted to early-stage (Stage I–III) patients at initial diagnosis with defined molecular subtype; recurrence time-to-event estimates use Kaplan–Meier (KM)-eligible Denom A (N = 272,285), after excluding patients without valid censoring/follow-up. Index diagnosis refers to this initial early-stage diagnosis date. Therapy lines were reconstructed in the primary analysis directly from the structured RWD360® medication data, anchored to the initial early-stage diagnosis (the medication-defined cohort: first systemic anti-cancer agent within 0–365 days of diagnosis; first line N = 183,642; Supplementary Section S7). The line-of-therapy classification supplied with the dataset, which identifies metastatic-setting treatment lines using proprietary line-advancement rules, is referred to as the metastatic line of therapy (metastatic LOT) and is reported as a comparator only; patients with a metastatic LOT line 1 record within 0–365 days after diagnosis form the metastatic LOT cohort (N = 10,140; 3.7% of Denom A; Supplementary Section S8.1).

**Figure 1.**
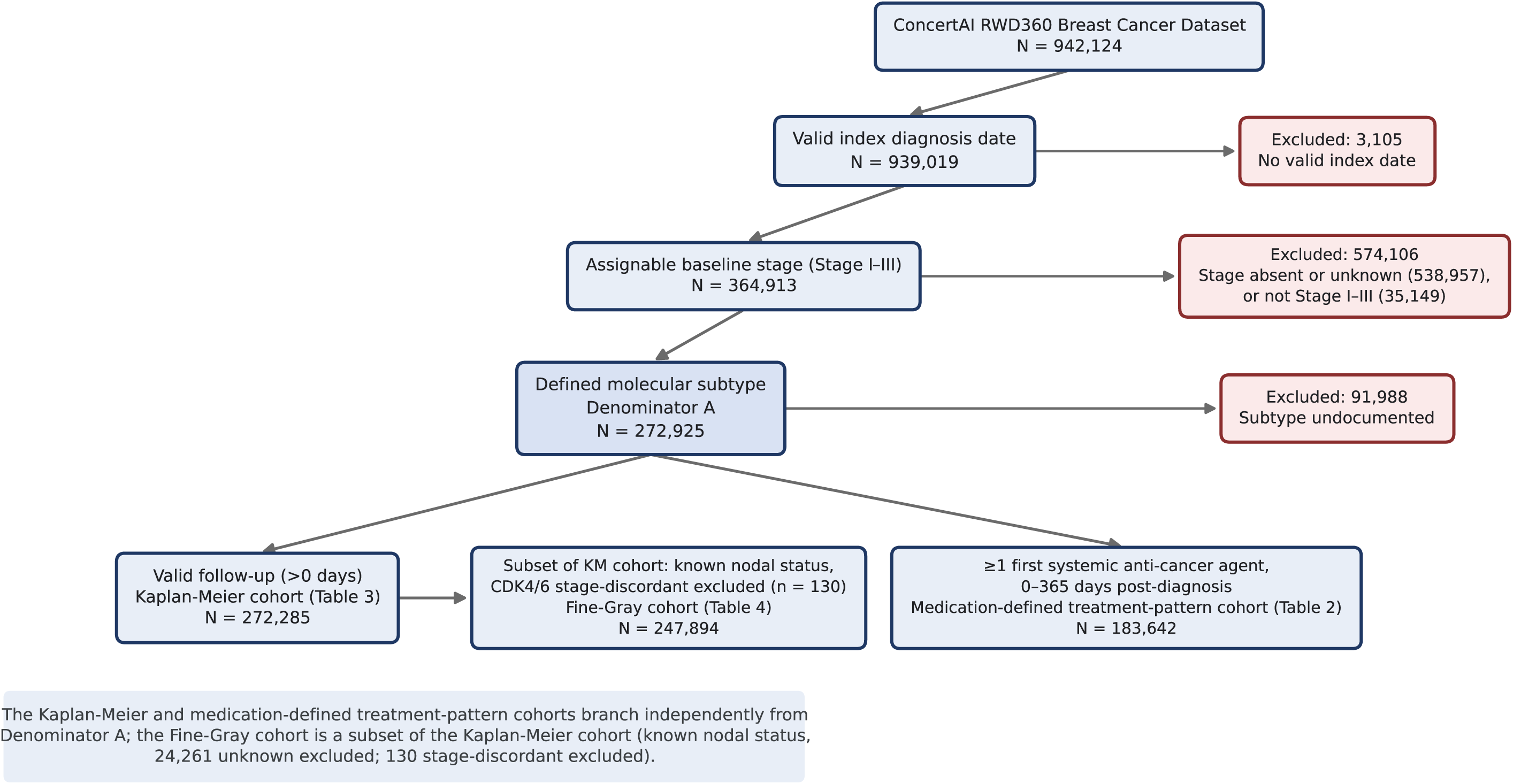
Patient flow diagram. Denominator A (N = 272,925) is the common root from which two cohorts branch: the KM-eligible Denom A cohort (Table 3, N = 272,285, requiring valid censor date and follow-up >0) and the medication-defined treatment-pattern cohort (Table 2, N = 183,642, requiring a first systemic anti-cancer agent within 0–365 days of diagnosis). The Fine-Gray competing-risks cohort (Table 4, N = 247,894) is a subset of the KM-eligible cohort: 272,285 minus 24,261 patients with unknown nodal status and 130 CDK4/6 stage-discordant patients. Data source: eTable 1.

**Table 2.** First-line treatment pathway summary by molecular subtype (medication-defined cohort, N = 183,642)

| **Pathway category** | **n** | **% of subtype** |
|---|---|---|
| **HER2+ (N = 29,581)** |  |  |
| HER2-containing therapy (other) | 16,158 | 54.6% |
| HER2 chemo + HER2 post-surgery | 2,216 | 7.5% |
| HER2 maintenance/continuation post-surgery | 193 | 0.7% |
| HER2-directed neoadjuvant chemo | 3,910 | 13.2% |
| Other HER2+ pattern | 6,479 | 21.9% |
| Anthracycline/chemo phase before surgery (AC-phase) | 334 | 1.1% |
| ADC-based therapy | 291 | 1.0% |
| **HR+/HER2− (N = 134,231)** |  |  |
| Chemotherapy only | 34,677 | 25.8% |
| Aromatase inhibitor (AI) alone | 74,699 | 55.6% |
| AI + CDK4/6 inhibitor | 1,259 | 0.9% |
| SERM (tamoxifen) | 21,115 | 15.7% |
| SERD + CDK4/6 inhibitor | 104 | 0.1% |
| CDK4/6 inhibitor only (no endocrine) | 99 | 0.1% |
| SERD alone | 152 | 0.1% |
| Other endocrine combination<sup>c</sup> | 1,478 | 1.1% |
| Other / no systemic therapy (incl. ADC-based regimens) | 648 | 0.5% |
| **TNBC (N = 19,830)** |  |  |
| Anthracycline-based - adjuvant | 771 | 3.9% |
| Other TNBC pattern<sup>a</sup> | 1,118 | 5.6% |
| Taxane/platinum - adjuvant | 910 | 4.6% |
| ADC-based therapy | 20 | 0.1% |
| Anthracycline-based - no surgery documented | 6,901 | 34.8% |
| Pembrolizumab - adjuvant continuation | 60 | 0.3% |
| Taxane/platinum - no surgery documented | 4,004 | 20.2% |
| Pembrolizumab chemo-IO - no surgery documented<sup>b</sup> | 2,126 | 10.7% |
| Anthracycline-based - neoadjuvant | 1,800 | 9.1% |
| Capecitabine post-neoadjuvant (CREATE-X) | 35 | 0.2% |
| Taxane/platinum - neoadjuvant | 691 | 3.5% |
| Pembrolizumab chemo-IO - neoadjuvant | 1,361 | 6.9% |
| PARP inhibitor (adjuvant - BRCA-mutated) | 33 | 0.2% |

*a Other TNBC pattern (5.6%, n = 1,118): regimens not assigned to a named pathway, including capecitabine started before surgery (timing inconsistent with standard neoadjuvant patterns; flagged for clinical review); composition detailed in eTable 5. b Pembrolizumab chemo-IO, no surgery documented (n = 2,126): pembrolizumab-exposed patients with no recorded surgery date, included in the 17.9% pembrolizumab prevalence estimate (n = 3,547, the sum of the three pembrolizumab rows; a pembrolizumab-exposed patient is assigned to the pembrolizumab row matching their surgery timing even when an ADC or capecitabine was also given). c Other endocrine combination (1.1%, n = 1,478): atypical multi-agent combinations (e.g., AI + SERM). ET = endocrine therapy; CDK4/6 = cyclin-dependent kinase 4/6 inhibitor; AI = aromatase inhibitor; SERM = selective estrogen receptor modulator; SERD = selective estrogen receptor degrader; TNBC = triple-negative breast cancer. HR+/HER2− rows above reflect the medication-defined (independent) cohort (N = 134,231), consistent with the Methods 2.2 base case. The independent pipeline does not separately classify ADC-based regimens for this subtype; they are included in the "Other / no systemic therapy" row. All three sections above are based on the medication-defined cohort (HR+/HER2− N = 134,231; HER2+ N = 29,581; TNBC N = 19,830). For HER2+ and TNBC, pathway categories are classified using the date of first breast-specific surgery (mastectomy or breast-conserving surgery; biopsies excluded) rather than the general procedure-date anchor (Supplementary Section S6). The choice of anchor changes the distribution of patients across surgery-timing-dependent categories; subtype totals (N = 29,581 HER2+, N = 19,830 TNBC) do not depend on the anchor. A breast-specific surgery record was available for approximately 27% (HER2+) and 30% (TNBC) of patients; patients without one are categorized as "no surgery documented." The ADC-based therapy category is unaffected by the anchor choice, as it does not depend on surgery timing. ADC = antibody-drug conjugate; IO = immunotherapy.*

**Table 3.** Kaplan–Meier and competing risks cumulative incidence of recurrence by molecular subtype.

| **Subtype** | **KM 5yr** | **KM 10yr** | **CIF 5yr<sup>a</sup>** | **CIF** | **CIF−KM** | **N (KM** |
|  |  |  |  | **10yr** | **5yr** | **denom)** |
|---|---|---|---|---|---|---|
| HR+/HER2− | 2.1% | 4.0% | 2.06% | 3.69% | −0.06 pp | 196,155 |
| HER2+ | 3.4% | 5.5% | 3.27% | 5.12% | −0.11 pp | 43,415 |
| TNBC | 4.2% | 6.1% | 3.92% | 5.51% | −0.26 pp | 32,715 |
| Overall<sup>b</sup> | 2.6% | 4.5% | 2.48% | 4.14% | −0.09 pp | 272,285 |

<sup>a</sup>CIF = cumulative incidence function; death without recurrence is the competing event. Rows restricted to KM-eligible Denom A (N = 272,285; valid censor date and follow-up >0); <sup>b</sup>Overall row is the pooled KM-eligible early-stage cohort. All CIF−KM differences are below 0.5 percentage points, showing numerically similar estimates in this cohort.

**Table 4.** Fine-Gray Competing-Risks Model for Recurrence. Panel A: Full early-stage cohort (N = 247,894; 6,620 recurrence events, 35,828 competing death events)

| **Predictor** | **SHR<sup>1</sup>** | **95% CI** | **p-value** |
|---|---|---|---|
| **HER2+ vs HR+/HER2− (ref)** | 1.257 | 1.181–1.338 | <0.001 |
| **TNBC vs HR+/HER2− (ref)** | 1.479 | 1.383–1.582 | <0.001 |
| **N1+ vs N0 (ref)** | 2.659 | 2.532–2.793 | <0.001 |
| **Age at diagnosis (per year)** | 1.000 | 0.999–1.001 | 0.728 |
| **Diagnosis year (per year)** | 0.965 | 0.962–0.968 | <0.001 |
| Panel B: HR+/HER2− subgroup (n = 178,493<sup>2</sup>) |  |  |  |
| **Predictor** | **SHR** | **95% CI** | **p** |
| **N1+ vs N0 (ref)** | 2.793 | 2.627–2.970 | <0.001 |
| **Age at diagnosis (per year)** | 0.999 | 0.998–1.000 | 0.168 |
| **Diagnosis year (per year)** | 0.963 | 0.959–0.967 | <0.001 |

*<sup>1</sup>SHR = subdistribution hazard ratio; competing event = death without documented recurrence; covariates: subtype, nodal status, age, diagnosis year. <sup>2</sup>Panel B restricted to patients with known nodal status and complete covariates. Age was entered as computed from the recorded birth year, which for patients aged 80 or older is a placeholder value rather than their age (see Section 3.5 for sensitivity analysis).*

Molecular subtypes were defined from biomarker records: HR+/HER2− (estrogen receptor [ER]-positive and/or progesterone receptor [PR]-positive on the most recent recorded ER and PR results, HER2-negative); HER2+ (any HER2 test result recorded as positive or an immunohistochemistry [IHC] score of 3+, regardless of hormone-receptor status, with IHC 0, 1+ or 2+ and no positive result recorded classed as HER2-negative); and TNBC (ER-, PR-, HER2-negative). Patients without biomarker information were excluded from subtype-specific analyses (Supplementary Section S2). Baseline stage was the earliest staging record, classified by rule-based standardization of structured fields (Supplementary Section S8.5).

### 2.3 Data Harmonization Framework

A seven-step pipeline standardized the native structured EHR data (Figure 2): (1) automated EHR ingestion; (2) staging and molecular-subtype classification; (3) treatment-pathway flag assignment; (4) stage-concordance screening, including a 33-test sanity-check suite; (5) feature engineering for downstream machine learning; (6) a competing-risks framework for the recurrence endpoint; and (7) internal consistency checks, sensitivity analyses, and external clinical contextualization. The pipeline and feature architecture are detailed in Supplementary Section S1 and eFigure 1.

**Figure 2.**
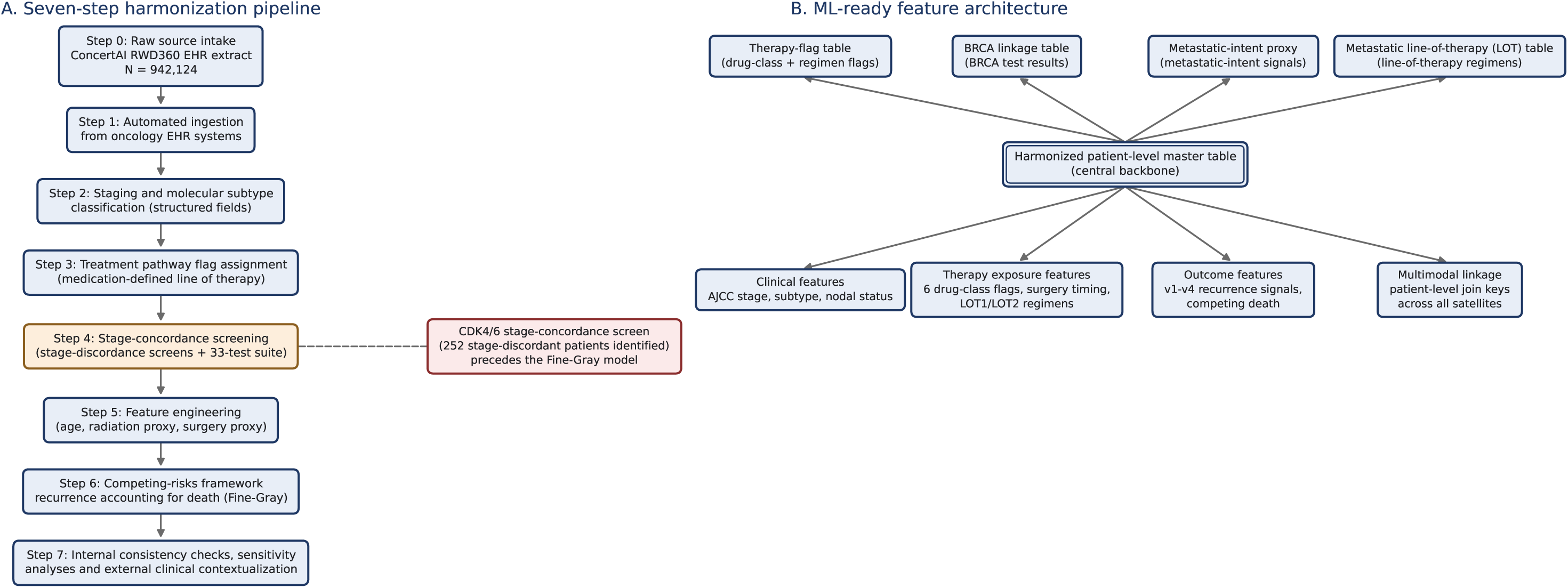
Seven-step harmonization pipeline and ML-ready feature architecture. Panel A: the seven-step harmonization pipeline (Step 0, raw source intake, followed by Steps 1–7), with the CDK4/6 stage-concordance screen shown as a gate preceding the Fine-Gray model. Panel B: the ML-ready feature architecture, with the harmonized patient-level master table as the central backbone joined by four satellite tables at analysis time (therapy flags, BRCA linkage, metastatic-intent proxy and metastatic LOT), feeding four feature taxonomy classes.

### 2.4 Stage-Concordance Screening

Stage-concordance screening identified records whose systemic-therapy pattern may be inconsistent with recorded early-stage disease. HR+/HER2− patients treated with first-line palbociclib or ribociclib were classified as stage-discordant when a Stage IV/M1 record or the metastatic-intent proxy was present, in the metastatic LOT cohort and identically in the medication-defined cohort; abemaciclib-only regimens were excluded because of its early-stage adjuvant indication (monarchE^5^). Ribociclib received US Food and Drug Administration (FDA) approval for adjuvant treatment of high-risk stage II–III HR+/HER2− early breast cancer in September 2024 (NATALEE^11^), so post-approval use was examined separately. Further screens examined first-line capecitabine in TNBC and regimen splitting in HER2+ patients (Supplementary Section S3).

### 2.5 Treatment Pathway Classification

First-line treatment pathways were characterized using three layers: therapy-class tagging via drug lists (six classes; Supplementary Section S2); timing relative to the first recorded breast-specific surgery, applied descriptively to HER2+ and TNBC categories only; and assignment to subtype-specific pathway categories (7 for HER2+, 9 for HR+/HER2−, and 14 for TNBC) via ordered conditional logic (Supplementary Section S8.2).

### 2.6 Recurrence Endpoint

Recurrence means progression from the initial early-stage diagnosis to metastatic disease, inferred from native structured fields, as no curated disease-status field was available; the endpoint was developed iteratively (Supplementary Section S8.3; eTable 2). Version 3 (v3), the primary endpoint, comprises a Stage IV or M1 record ≥14 days after the index date; inherited version 2 (v2) candidates (a new chemotherapy start [LOT2] or late radiation, each at least 365 days after diagnosis); and a metastatic-intent therapy proxy, an agent with an established metastatic-line indication initiated ≥180 days after diagnosis, a buffer that excludes adjuvant-setting use of dual-indication agents. Version 4 (v4), a sensitivity analysis, adds all-cause death to v3 as an upper-bound recurrence surrogate.

Patients metastatic at diagnosis have no recurrence endpoint. Events are dated from the qualifying structured signal, so event timing is approximate. Locoregional recurrence, second primary cancers, and recurrences managed without a change in staging or systemic therapy cannot be reliably identified, and late radiation, directed mostly to locoregional sites, can enter the endpoint. v3 is therefore a proxy for metastatic recurrence that may both miss and over-include events, and it has not been compared with chart-abstracted recurrence, which is not available for this dataset.

### 2.7 Statistical Analysis

Continuous variables are reported as median (IQR) and categorical variables as counts (%). Cumulative recurrence incidence was estimated via the KM method with Greenwood confidence intervals at 5 and 10 years in KM-eligible Denom A; all-stages estimates (N = 371,817) are a sensitivity analysis (eTable 4). Cumulative incidence was additionally estimated treating death as a competing event. Multivariable analysis used Fine-Gray competing-risks regression^12^ (death without recurrence as the competing event) with covariates of molecular subtype, nodal status, age at diagnosis, and diagnosis year, plus a subgroup model within HR+/HER2− disease, in patients with known nodal status not excluded by the CDK4/6 stage-concordance screening (eTable 1). As part of the data provider’s de-identification practice, exact birth year is not released for patients aged 80 or older (20.3% of Denominator A); their minimum possible age was used in descriptive statistics (Table 1), whereas the Fine-Gray models used age computed from the recorded birth year, which for these patients is a placeholder value. Fine-Gray regression was preferred over Cox regression because proportional hazards assumptions, tested via Schoenfeld residuals,^13^ were violated for molecular subtype, nodal status, and diagnosis year (all p<10⁻¹⁴), with substantial competing mortality. The proportional subdistribution-hazards assumption was not separately tested for the Fine-Gray model. Two-sided p<0.05 was considered significant, with no multiple-comparison adjustment or imputation.

Sensitivity analyses added a suppressed-birth-year indicator, applied delayed entry (Kaplan–Meier and Cox models) from each patient’s first active record in the data network, removed the radiation source from v2, and restricted staging records to structured-EHR provenance. The study cohorts and outcome questions were defined before data access; analytic specifications, including all sensitivity analyses, were developed during data exploration and are post hoc. Supporting analyses related v3 to all-cause mortality and follow-on care versus selected non-event controls. Treatment frequencies were contextualized against National Cancer Database (NCDB) figures and published evidence (Supplementary Sections S4, S5 and S8.4).

Analyses used R 4.6.0^14^ (survival 3.8-6,^15^ cmprsk 2.2-12^16^) and Python; code is version-controlled (https://github.com/haclab-emory/concertai-bc-harmonization), available to reviewers on request and to be made public with a Zenodo DOI at publication (Reproducibility Appendix).

## 3. Results

### 3.1 Study Population

Application of the seven-step harmonization pipeline to 942,124 RWD360^®^ patients yielded 272,925 early-stage patients with defined molecular subtype (Denom A; Table 1): HR+/HER2− 72.0%, HER2+ 16.0% and TNBC 12.0%, closely matching published Surveillance, Epidemiology, and End Results (SEER) population estimates (∼73%/15%/12%),^17^ supporting the generalizability of the early-stage denominator. The medication-defined treatment-pattern cohort comprised 183,642 patients (Table 1; exclusions in Figure 1 and eTable 1). The metastatic LOT cohort represents 3.7% of Denominator A, versus 67.3% for whom a first systemic anti-cancer agent is identifiable from the structured medication table; only 8.2% of early-stage patients appear in the metastatic LOT at any line, and the metastatic LOT cohort was enriched for HER2+ and TNBC, consistent with a therapy-engaged subset (Supplementary Section S7; eTable S-LOT1d).

Stage missingness (57.4% of the full cohort) traced to no staging record in the source table (n = 409,714) or an earliest staging entry with no assignable stage I–IV (n = 131,345; Supplementary Section S8.5), consistent with a dataset built entirely from native structured EHR fields. Subtype missingness showed no large difference in crude documented-recurrence rates in early-stage cohorts (3.68% vs 3.09%, known vs missing subtype). Racial/ethnic composition (Table 1) reflects incomplete ethnicity capture typical of US EHR systems.

### 3.2 Treatment Patterns by Subtype

Among 29,581 HER2+ patients in the medication-defined cohort, HER2-directed therapy was present in most regimens (Table 2). Among 134,231 HR+/HER2− patients, 132,105 (98.4%) were classified into one of seven defined single-agent or CDK4/6-combination pathways. Among 19,830 TNBC patients, treatment patterns showed greater heterogeneity: anthracycline-based regimens were most common (47.8%), followed by taxane/platinum regimens (28.3%) and pembrolizumab-containing therapies (17.9%). These three regimen groups without a documented breast-specific surgery record accounted for 65.7% of TNBC patients, which largely reflects the limited availability of breast-specific surgical records (approximately 30% of patients) and may also reflect deferred surgery, palliative-intent care, or care received outside the ConcertAI network. In the medication-defined cohort, first-line HR+/HER2− therapy is predominantly endocrine (≈73%, versus 41.6% in the metastatic LOT comparator) and first-line CDK4/6-inhibitor use is ≈1% (versus 10.6%; eTable S-LOT1a), indicating that the CDK4/6 and other advanced-setting rates are properties of the therapy-engaged subset rather than population-level adoption estimates. In HR+/HER2− trajectories stratified by nodal status to contextualize against TAILORx (N0)^18^ and RxPONDER (N1+),^19^ adjuvant chemotherapy was more frequent in node-positive disease (N1+ 32.1% vs N0 9.5%; eTables 6 and 7; Supplementary Section S8.6).

### 3.3 Recurrence Outcomes

The v3 composite recurrence endpoint captured 35,536 events across all stages, of which 10,014 occurred in KM-eligible Denom A (N = 272,285; Table 3). Staging progression was the driving signal in 77.2% of events, inherited v2 signals alone in 11.9% (all radiation-sourced), and the metastatic-intent proxy alone in 10.9% (eTable 2). In KM-eligible Denom A, 81.3% were censored, 3.7% had recurrence and 15.0% died without recurrence. The v3 KM estimates at 5 years (HR+/HER2− 2.1%; HER2+ 3.4%; TNBC 4.2%) are the primary proxy estimates, bracketed by v4 upper-bound estimates of 8.9%, 10.4%, and 17.8% (eTable 4); KM and competing-risks estimates differed by ≤0.26 percentage points. Cause of death is not recorded, so breast-cancer-specific mortality could not be reported.

Supporting analyses were consistent with the clinical plausibility of the v3 proxy (eTable S-REC1). A v3 event was associated with subsequent mortality in the time-dependent Cox model (hazard ratio, 7.12; 95% confidence interval [CI], 6.93–7.32). Among 4,372 staging-progression-only events, 31.9% had a subsequent medication start from a drug panel and 17.4% had a palliative care goal recorded within 180 days, compared with 2.9% and 0.8% among 4,239 selected non-event controls. The drug panel includes agents with adjuvant as well as metastatic indications; these records do not independently establish treatment intent. Events identified only by radiation at least 365 days after diagnosis (1,920 of 10,014 v3 events, 19.2%) had weaker supporting evidence. Removing the radiation source lowered five-year v3 cumulative recurrence from 2.1% to 1.6% (HR+/HER2−), 3.4% to 2.7% (HER2+) and 4.2% to 3.4% (TNBC); the corresponding v4 estimates changed less (HR+/HER2−, 8.9% to 8.5%), and the HR+/HER2− N1+ versus N0 subdistribution hazard ratio was 3.29 (95% CI 3.06–3.53) compared with 2.85 (2.68–3.03) in the same reconstruction. Restricting staging records to structured-EHR provenance changed five-year KM estimates by <0.03 percentage points (Supplementary Section S8.7).

### 3.4 Stage-Concordance Screening and External Contextualization

CDK4/6 inhibitor screening identified 252 stage-discordant patients among 547 HR+/HER2− patients in the metastatic LOT cohort treated with first-line palbociclib or ribociclib (46.1%), and 342 among 984 palbociclib/ribociclib-screened patients in the medication-defined cohort (34.8%; eTable 3). Among stage-discordant patients with an evaluable recurrence endpoint, recurrence was 76.8% (n = 203) in the metastatic LOT screen and 71.5% (n = 263) in the medication-defined screen, versus background rates of 3.2% and 2.6%, respectively; because both draw on related signals, this is a plausibility check, not independent validation. Exclusions changed the HR+/HER2− cohort by 0.13% (252/196,537; metastatic LOT exclusion set) and 0.28% (374/134,231; union with the medication-defined screen). Among 160 TNBC patients in the metastatic LOT cohort on first-line capecitabine, 8.8% showed a clinically atypical pre-surgery pattern, and the HER2+ regimen-splitting check identified zero confirmed misassignments. Pembrolizumab-containing therapy was observed in 17.9% of TNBC, and real-world use of KEYNOTE-522-type regimens has been reported;^20^ adjuvant capecitabine was observed in 0.2% of the TNBC cohort (a likely lower bound). Neither of these rates nor CDK4/6 inhibitor use (1.7% of aromatase inhibitor-treated HR+/HER2− patients) could be benchmarked against a directly comparable community-wide adoption estimate. The HR+/HER2− nodal subdistribution hazard ratio (Section 3.5) was directionally consistent with the higher long-term recurrence risk associated with node-positive disease reported by the Early Breast Cancer Trialists’ Collaborative Group (EBCTCG).^21^ Neoadjuvant chemotherapy rates (first chemotherapy before the first general-procedure surgery date, a different anchor from Table 2) were 6.0% (HR+/HER2−), 16.4% (HER2+) and 18.7% (TNBC); NCDB benchmarks^22–24^ were derived on different denominators and populations and are shown for context only (eTables 8 and S-LOT1b; Supplementary Sections S5 and S8.8).

### 3.5 Fine-Gray Competing-Risks Regression

A Fine-Gray competing-risks model was fitted on the node-known early-stage cohort (N = 247,894; 6,620 recurrence events, 35,828 competing deaths); the HR+/HER2− subgroup model used 178,493 patients with known nodal status and complete covariates (Table 4). Node-positive disease was associated with a higher subdistribution hazard of recurrence (N1+ vs N0 subdistribution hazard ratio [SHR] 2.659 in the full cohort; 2.793, 95% CI 2.627–2.970, in HR+/HER2− disease). Recurrence hazard declined with later diagnosis year (SHR 0.965 per year in the full cohort and 0.963 in the HR+/HER2− subgroup). Adding a suppressed-birth-year indicator left the results essentially unchanged (Supplementary Section S6).

## 4. Discussion

This study’s central contribution is a transparent approach to constructing a recurrence endpoint, which did not exist in the source data, on a reproducible harmonization framework. No curated disease-status field was available, and the response-status columns present were null for all 1,084,056 surgery-domain records. Endpoint construction therefore becomes the analytic problem itself: we specified each contributing signal, reconstructed its composition and reported the primary v3 proxy with the death-inclusive v4 sensitivity estimate rather than a single point estimate. These results suggest that a clinically plausible recurrence proxy can be constructed from native structured EHR data alone, in a cohort where abstraction from unstructured records would be impractical.

Previous studies have derived recurrence using administrative algorithms validated against medical-record review,^25^ rule-based EHR algorithms compared with manually curated recurrence,^26^ and natural language processing of clinical notes and radiology reports in metastatic breast cancer^27^; large-scale recurrence outcomes for early-stage disease remain an unmet need. Our contribution is the explicit specification of structured-field signals, their observed contributions and denominator-specific sensitivity analyses within a reusable harmonization framework. The supporting analyses do not establish sensitivity, specificity or predictive values against an independent recurrence reference.

Most published analyses of real-world breast cancer datasets are limited to question-specific cohorts, typically defined by stage or receptor subtype. Machine-learning applications instead require reusable, validated features and endpoints supporting multiple downstream questions without re-deriving cohort logic each time. Each pipeline step targets a specific source of bias or misclassification, and the endpoint construction, the denominator hierarchy and the code are fully specified and reproducible rather than described in prose; stage-concordance screening and the denominator hierarchy are preconditions for using these outputs in downstream predictive modeling.

Several checks support clinical plausibility. The v3/v4 bracket was contextualized against trial-derived event ranges from TAILORx,^18^ APHINITY^3^ and KEYNOTE-522^7^ (eFigure 2), which support plausibility but are not endpoint-matched external validation. The nodal association was directionally consistent with EBCTCG data.^21^ These checks indicate clinically coherent outputs rather than harmonization artifacts, although they do not constitute external validation, and they rest on screened data: stage-concordance screening indicated that a substantial share of apparent early-stage CDK4/6 use reflected misclassified metastatic disease.

The decline in recurrence hazard with later diagnosis year is consistent with treatment intensification but cannot be attributed to a single intervention (Supplementary Section S6).

Community oncology practice, shaped by comorbidity burden, insurance access, and local protocols, is inherently more heterogeneous than trial populations, so benchmarks with community-scale denominators are needed. Future extensions include target trial emulation, multimodal linkage with whole-exome BRCA data and classification-model development using the feature architecture (Supplementary Section S8.9).

This framework’s strengths include the utilization of a large, diverse national community-oncology cohort, treatment-pathway classification checked against FDA approvals and clinical guidelines, systematic internal consistency checks (33-test suite, stage-concordance screening), and full reproducibility via version-controlled code and open-source dependencies.

## Limitations

Treatment-era coverage concentrates before 2022, preceding subsequent CDK4/6 and immunotherapy approvals; the CDK4/6 inhibitor rate among AI-treated HR+/HER2− patients (1.7%) combines a mixed-era cohort and multiple agents and is not validated against published real-world estimates.^28^ No patient-level adherence data exist. Neoadjuvant versus adjuvant classification of HER2+ and TNBC pathways relies on a breast-specific surgical anchor available for only approximately 27–30% of patients in the medication-defined cohort, so timing-dependent categories are descriptive lower bounds. American Joint Committee on Cancer (AJCC) staging edition is not tracked, and staging heterogeneity across diagnosis years cannot be ruled out. In KM-eligible Denominator A, 9.8% of patients first appeared in the data network more than a year after diagnosis, so early follow-up is unobserved for some patients; left-truncated and 2010-onward analyses gave consistent findings. The recurrence endpoint was not validated against chart-abstracted recurrence, which is not available, and stage-stratified external validation was not attempted; supporting analyses assess clinical plausibility rather than diagnostic accuracy. Event dates are approximate: among all-stage v3 events with at least two candidate dates (n = 14,473), the median spread between signal dates was 274 days, an exploratory measure of how far apart the signal dates are, not error against a true recurrence date. Late radiation, the least specific signal, identified 19.2% of v3 events in KM-eligible Denominator A and cannot distinguish locoregional recurrence, delayed adjuvant or reconstruction-related treatment, or a second primary from metastatic recurrence; absolute v3 rates are therefore proxy estimates that depend on this signal, although the subtype ordering and nodal association were maintained without it. The v3–v4 range is a sensitivity bracket, not a statistically validated interval. Causal inference is not possible: hazard ratios describe associations that may reflect confounding by indication, access, or comorbidity burden, and no statistical analysis plan was prespecified, so results should be read as descriptive and hypothesis-generating. Generalizability to non-US settings, specialty centers, or metastatic cohorts is unknown. Ages of patients aged 80 or older are lower bounds. In the Fine-Gray models, age was taken from the recorded birth year; because birth year is suppressed for patients aged 80 or older, age is misrecorded for this group. The metastatic LOT includes only 8.2% of early-stage patients and is reported as a comparator only. A claims-based medication source under-captured clinic-administered intravenous agents and was used only as a sensitivity analysis, under which all qualitative findings were preserved (Supplementary Section S8.9).

## Conclusions

This study documents a reproducible, multidomain harmonization framework and AI/ML-ready cohort infrastructure for large EHR-based oncology datasets. Where no curated recurrence variable is available, specifying endpoint construction explicitly and reporting a sensitivity range allows interpretable downstream estimates. Benchmarking real-world estimates against community-scale, not academic-trial, populations is essential for valid interpretation.

## Declarations

### Ethics approval

This study was reviewed and approved by the Emory University Institutional Review Board (protocol 2025P010109; approved April 2025) and used de-identified data only. The study was conducted in accordance with the Declaration of Helsinki. Individual informed consent was not obtained because only de-identified data were analyzed.

### Data availability

The data were licensed from ConcertAI (RWD360®) and are not publicly available. Access is available through ConcertAI subject to a data use agreement. Analysis code is held at https://github.com/haclab-emory/concertai-bc-harmonization; it is available to reviewers on request and will be made public, with a Zenodo DOI, at publication.

### Author contributions

Arsh Shah: Formal analysis, Software, Data curation, Writing – review & editing. Winnie Lau: Formal analysis, Software, Data curation, Writing – review & editing. Rou-Zhen Chen: Formal analysis, Software, Data curation, Writing – review & editing. Sheenu Chandwani: Resources, Writing – review & editing. Michael R. Rossi: Resources, Writing – review & editing. Shipra Gandhi: Writing – review & editing. Madison Canning: Validation, Writing – review & editing. Ravi B. Parikh: Conceptualization, Supervision, Writing – review & editing. Paramita Chatterjee: Conceptualization, Methodology, Software, Formal analysis, Data curation, Investigation, Visualization, Project administration, Supervision, Writing – original draft, Writing – review & editing. Arsh Shah and Winnie Lau contributed equally.

### Declaration of Generative AI and AI-assisted technologies in the writing process

During the preparation of this work the authors used Claude (Anthropic) in order to edit and condense the text, improve readability and language, and check the consistency of reported numbers. After using this tool, the authors reviewed and edited the content as needed and take full responsibility for the content of the publication.

## Abbreviations

ADC: antibody-drug conjugate
AI/ML: artificial intelligence/machine learning
AJCC: American Joint Committee on Cancer
CDK4/6: cyclin-dependent kinase 4/6
CI: confidence interval
CIF: cumulative incidence function
Denom A: Denominator A
EBCTCG: Early Breast Cancer Trialists’ Collaborative Group
EHR: electronic health record
ER: estrogen receptor
ET: endocrine therapy
FDA: US Food and Drug Administration
HER2: human epidermal growth factor receptor 2
HR+: hormone receptor-positive
IHC: immunohistochemistry
IO: immunotherapy
IQR: interquartile range
KM: Kaplan–Meier
LOT: line of therapy
LOT2: second line of therapy
ML: machine learning
NCDB: National Cancer Database
PARP: poly(ADP-ribose) polymerase
PR: progesterone receptor
RWD: real-world data
SEER: Surveillance, Epidemiology, and End Results
SHR: subdistribution hazard ratio
TNBC: triple-negative breast cancer
v3/v4: recurrence endpoint versions 3 and 4

