## Supplementary File for "Reproducible Multidomain Harmonization Framework for AI/ML-Ready Real-World Oncology Data: Pipeline Development, Stage-Concordance Measurement, and Treatment Pattern Analysis in Early-Stage Breast Cancer"


#### eTable 1. Patient cohort derivation: exact CONSORT counts

All counts were confirmed from the harmonized patient-level master table derived from the RWD360® dataset (frozen March 2026 build). Denom A requires a valid index diagnosis date; 334 early-stage patients with a defined subtype but no valid index date are therefore excluded. KM-eligible Denom A = 272,285, excluding 640 Denom A patients without a valid censor date or follow-up >0.

| Step | N at step | N excluded | Exclusion reason |
| --- | --- | --- | --- |
| ConcertAI RWD360® Breast Cancer Dataset | 942,124 | — | — |
| Exclude: missing index diagnosis date | 939,019 | 3,105 | No valid index date |
| Exclude: no assignable baseline stage | 364,913 | 574,106 | Stage absent or unknown, or not Stage I–III |
| Exclude: missing molecular subtype | 272,925 | 91,988 | Subtype undocumented |
| Denominator A (primary early-stage cohort) | **272,925** | — | Primary early-stage analytic cohort; KM analyses use KM-eligible Denom A (N=272,285) |
| Exclude: no valid follow-up time | 272,285 | 640 | censor date missing or follow-up not greater than zero; KM denominator for Table 3 recurrence estimates |
| Exclude: unknown nodal status among KM-eligible patients | 248,024 | 24,261 | Known nodal status required for the Fine-Gray primary model |
| Fine-Gray primary competing-risks cohort | 247,894 | 130 | CDK4/6 stage-discordant patients from the deduplicated screen list that overlap the Fine-Gray model cohort excluded |
| Exclude: no first-line systemic anti-cancer agent within 0–365 days of diagnosis | 183,642 | 89,283 | No first-line agent identifiable in the structured medication table |
| **Medication-defined treatment-pattern cohort** | **183,642** | — | Treatment-pattern analyses (HR+/HER2− 134,231; HER2+ 29,581; TNBC 19,830) |

| Step | N at step | N excluded | Exclusion reason |
| --- | --- | --- | --- |
| **Comparator: metastatic LOT cohort (line 1)** | **10,140** | — | Data provider's metastatic line-of-therapy classification, reported as a comparator only (3.7% of Denominator A) |
| Denom C: node-known HR+/HER2− medication-defined subset | 123,452 | 10,779 | Unknown node status excluded (N0 88,493; N1+ 34,959) |
| All-stages KM sensitivity denominator | 371,817 | — | All-stages sensitivity analysis; primary KM uses KM-eligible Denom A (N=272,285) |

Denom A = early-stage (Stage I–III) + defined molecular subtype + valid index diagnosis date. KM-eligible Denom A = Denom A + valid censor date + follow-up >0 days (N = 272,285). The Fine-Gray primary cohort is derived from KM-eligible Denom A by restricting to patients with known nodal status and excluding the 130 CDK4/6 stage-discordant patients that overlap this model cohort, yielding N = 247,894. Metastatic LOT comparator cohort = Denom A + metastatic LOT line 1 within 0–365 days. All-stages KM sensitivity denominator = all stages with defined subtype + valid dates + follow-up >0 days. The full CDK4/6 screen identified 252 unique stage-discordant patients among 547 unique screened patients; per-drug counts are not additive.

#### eTable 2. Recurrence endpoint version history and signal composition

| Version | Signals added | Note |
| --- | --- | --- |
| v1 | Staging progression to M1/Stage IV | Conservative anchor |
| v2 | v1 + therapy sequences + late radiation (≥365d) + staging progression (≥14 days) | Cumulative: v1 + expanded signals |
| **v3 PRIMARY** | **v2 + metastatic-intent therapy proxy (≥180d buffer)** | **Primary endpoint, all analyses** |
| v4 sensitivity | v3 + death (any cause) as recurrence surrogate | Upper bound only (§3.3) |

*v3 is the primary endpoint for all analyses. Signal-source attribution for 35,536 v3 events: staging progression 77.2% (n=27,437); inherited v2 signals alone 11.9% (n=4,240); metastatic-intent proxy sole signal 10.9% (n=3,859). All 4,240 inherited-v2-alone events had stored driver v2 recurrence, v2 source radiation, and a negative 12-month post-progression radiation flag. The separate 12-month post-progression radiation flag identified 656 events (1.8%), all with a staging-progression signal; it is distinct from the radiation source used to construct v2. Source: frozen signal-attribution outputs (staging, metastatic-proxy and inherited-signal counts); radiation count recomputed from the 12-month post-progression radiation flag.*

#### eTable 3. CDK4/6 stage discordance screen

Palbociclib and ribociclib were screened for stage discordance among early-stage HR+/HER2− patients in the metastatic LOT cohort. Abemaciclib was excluded because of its monarchE early-stage adjuvant approval (October 2021). The per-drug confirmed counts were palbociclib n=176 and ribociclib n=80; these are not additive because four stage-discordant patients appeared in both per-drug screens, yielding 252 unique stage-discordant patients. In both screens, regimens containing abemaciclib together with palbociclib or ribociclib were retained in the screened set, and abemaciclib-only regimens were excluded because of its early-stage adjuvant indication (monarchE). The metastatic LOT values are from the frozen March 2026 audit outputs (547 screened patients; 252 stage-discordant patients); the medication-defined values are from the identical screen applied to the medication-defined HR+/HER2− cohort (N = 134,231).

| Drug | Flagged | Confirmed stage-discordant | Discordance rate | Recurrence rate (evaluable endpoint) | Background rate |
| --- | --- | --- | --- | --- | --- |
| Palbociclib (metastatic LOT cohort) | 386 | 176 | 45.6% | 78.0% (n = 141) | 3.2% |
| Ribociclib (metastatic LOT cohort) | 170 | 80 | 47.1% | 74.2% (n = 66) | 3.2% |
| Combined, deduplicated (metastatic LOT cohort) | 547 | 252 | 46.1% | 76.8% (n = 203) | 3.2% |
| Ribociclib non-discordant (metastatic LOT cohort) | 90 | 0 | — | <11 events among 90 patients | 3.2% |
| Palbociclib-containing (medication-defined cohort, N = 134,231) | 653 | 243 | 37.2% | 70.5% (n = 183) | 2.6% |
| Ribociclib-containing (medication-defined cohort, N = 134,231) | 347 | 105 | 30.3% | 74.1% (n = 85) | 2.6% |
| Total, deduplicated (medication-defined cohort, N = 134,231) | 984 | 342 | 34.8% | 71.5% (n = 263) | 2.6% |

Stage discordance defined as M1/Stage IV staging record (240/252; 95.2%) or metastatic-intent therapy proxy (12/252; 4.8%). Recurrence rate was used as a plausibility check on the classification signal, not as the stage discordance criterion. Non-discordant ribociclib patients (n=90; <11 recurrence events) are consistent with genuinely low-risk early-stage patients or post-September 2024 FDA adjuvant approval users; retained in cohort. Cohort impact of excluding 252 unique stage-discordant patients: <0.13% of HR+/HER2− early-stage patients.

#### eTable 4. Kaplan–Meier estimates: v3 primary endpoint and v4 upper-bound sensitivity

Primary analysis (Panel A): KM-eligible Denom A, defined as early-stage cohort with defined subtype, valid index diagnosis date, valid censor date, and follow-up >0 days (N = 272,285; 640 fewer than full Denom A). Sensitivity (Panel B): all stages with defined subtype, valid dates, and follow-up >0 days (N = 371,817).

| Subtype | v3 1-yr | v3 5-yr | v3 10-yr | v4 1-yr | v4 5-yr | v4 10-yr | N (KM denom) |
| --- | --- | --- | --- | --- | --- | --- | --- |
| **Panel A. KM-eligible Denom A (primary)** | | | | | | | |
| HR+/HER2− | 0.44% | 2.12% | 3.97% | 1.27% | 8.93% | 20.17% | 196,155 |

| | | | | | | | |
|---|---|---|---|---|---|---|---|
| HER2+ | 0.75% | 3.38% | 5.45% | 1.87% | 10.38% | 20.25% | 43,415 |
| TNBC | 0.91% | 4.18% | 6.11% | 3.70% | 17.76% | 26.68% | 32,715 |
| Overall | 0.54% | 2.57% | 4.46% | 1.66% | 10.22% | 20.94% | 272,285 |
| **Panel B. All stages (sensitivity)** | | | | | | | |
| HR+/HER2− | 1.32% | 3.71% | 6.06% | 2.33% | 11.18% | 22.89% | 263,840 |
| HER2+ | 2.30% | 5.96% | 8.79% | 3.69% | 13.82% | 24.54% | 63,155 |
| TNBC | 2.06% | 6.18% | 8.41% | 5.31% | 20.77% | 29.78% | 44,822 |
| Overall | 1.57% | 4.39% | 6.81% | 2.92% | 12.79% | 23.99% | 371,817 |

v3 = primary composite recurrence endpoint (staging progression + therapy sequences + metastatic-intent proxy; 180-day adjuvant buffer). v4 = sensitivity analysis treating any death as a recurrence surrogate; a death-inclusive sensitivity estimate. Panel A (KM-eligible Denom A) is the primary analysis reported in Table 3 and §3.3; Panel B (all stages) is retained as a sensitivity analysis. Because de novo Stage IV patients cannot “recur,” their inclusion in Panel B inflates the apparent rate; the early-stage cohort is therefore primary. The v3→v4 gap reflects both non-cancer deaths (overcounting) and undocumented cancer deaths (undercounting); v3 remains the primary endpoint.

### eTable 5. Composition of “Other TNBC Pattern” Regimens (Table 2, footnote a)

| Regimen category | N | % of Other TNBC pattern (n = 1,118) | Identification criteria |
| --- | --- | --- | --- |
| ADC-based therapy | 0 | 0.0% | sacituzumab govitecan or trastuzumab deruxtecan present in the regimen (regex SACITUZUMAB\|GOVITECAN\|TRASTUZUMAB DERUXTECAN\|DERUXTECAN\|TRODELVY\|ENHERTU) |
| Capecitabine-containing | 169 | 15.1% | capecitabine present (CAPECITABINE), not already classified above; includes capecitabine started before surgery (Table 2, footnote a) |
| Cyclophosphamide + fluorouracil (CMF-like; methotrexate not captured) | 250 | 22.4% | cyclophosphamide and fluorouracil both present, no anthracycline (doxorubicin, epirubicin), not classified above |
| Eribulin/gemcitabine/vinorelbine (metastatic-type agents) | 19 | 1.7% | eribulin, gemcitabine or vinorelbine present, not classified above |
| Endocrine therapy without chemotherapy (off-label endocrine for TNBC) | 629 | 56.3% | an endocrine agent present (tamoxifen/toremifene/AI/fulvestrant/elacestrant/LHRH) AND no agent from the chemotherapy list |
| Other chemotherapy | 36 | 3.2% | any other agent on the chemotherapy list present, not classified above |
| Residual: no recognised systemic anti-cancer agent | 15 | 1.3% | no recognised systemic anti-cancer agent in the regimen string |
| **Total (Other TNBC pattern)** | **1,118** | **100.0%** | |

*Detailed breakdown of the 1,118 TNBC patients (5.6% of the 19,830-patient medication-defined TNBC cohort) coded as “Other TNBC pattern” in Table 2, with the identification logic used for each subcategory. Categories are mutually exclusive and were assigned in the order shown, each patient receiving the first matching rule. The residual row (15 patients, 1.3% of the Other TNBC pattern) contains regimens with no recognised systemic anti-cancer agent. Counts are from the medication-defined cohort pathway rebuild (N = 19,830 TNBC).*

### eFigure 1. Seven-step harmonization pipeline

| Step | Input file(s) | Key processing decision | Output artifact |
| --- | --- | --- | --- |
| 0 | RWD360® EHR source extract | Ingest full source population (N=942,124) | Source extract |
| 1 | Source extract | Automated ingestion from oncology EHR systems; standardize schema | Ingested tables |
| 2 | Ingested tables | Staging and molecular subtype classification from structured fields (rule-based standardization of staging, biomarker and receptor result values) | Staged and subtyped table |
| 3 | Staged and subtyped table + line-of-therapy records | Treatment pathway flag assignment via ordered treatment-pathway classification (7, 9 and 14 named categories for HER2+, HR+/HER2− and TNBC) | First-line regimen table (pathway category) |
| 4 | First-line regimen table | Stage-concordance screening: CDK4/6 stage-discordance check (252 and 342 stage-discordant patients in the metastatic LOT and medication-defined screens) + 33-test sanity suite | Screened (flagged) table |
| 5 | Screened (flagged) table | Feature engineering: age, palliative-radiation proxy, surgery-timing proxy | Harmonized patient-level master table |
| 6 | Harmonized patient-level master table | Recurrence endpoint construction (v3 primary, v4 sensitivity) and competing-risks framework (Fine-Gray, death as competing event) | Recurrence model outputs |
| 7 | Recurrence model outputs | Internal consistency checks, sensitivity analyses, and contextualization against published stage-specific rates and trial/NCDB benchmarks | eTable 8 benchmark comparison |

The seven-step harmonization pipeline applied to RWD360® data. Steps 0–7 show inputs, key processing decisions, and output artifacts. The CDK4/6 stage discordance screen (Step 4 gate) is shown as a pre-modeling step; the final deduplicated palbociclib/ribociclib exclusion list contained 252 unique stage-discordant patients.

### eFigure 2. v3–v4 recurrence bracket contextualized against published trial-derived event ranges

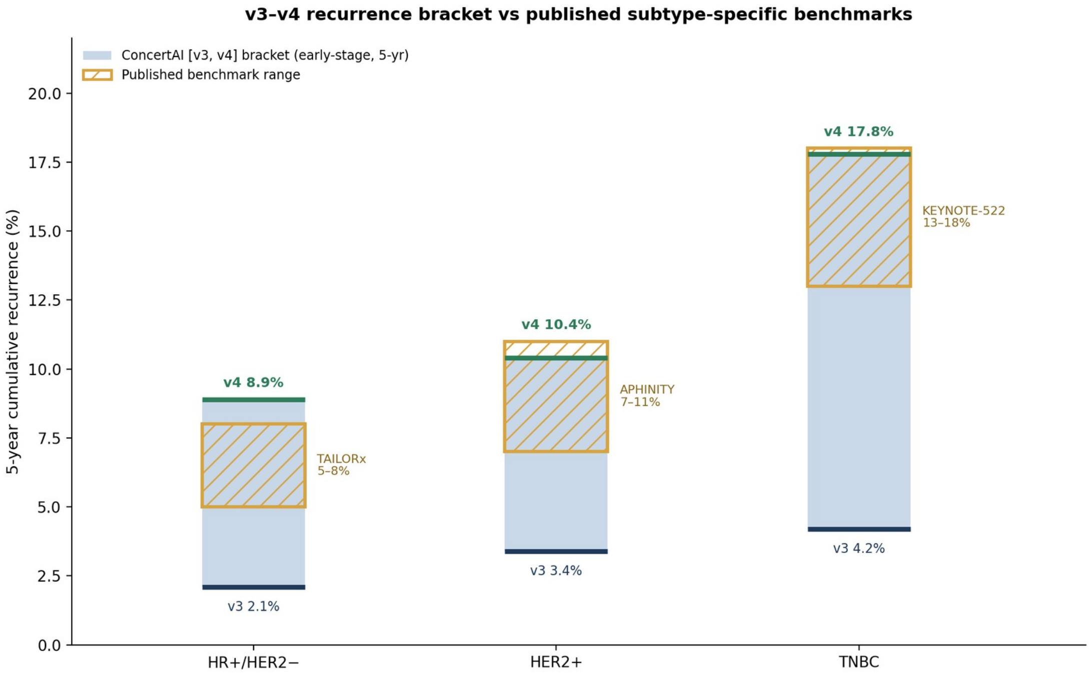


Five-year cumulative recurrence by molecular subtype (KM-eligible Denom A; N = 272,285). Bars show the [v3, v4] interval in this cohort: v3 primary proxy endpoint and v4 upper-bound sensitivity analysis (all-cause death treated as a recurrence surrogate). Shaded boxes show published trial-derived event ranges: HR+/HER2− 5–8% (TAILORx, manuscript ref. 18); HER2+ 7–11% (APHINITY, manuscript ref. 3); TNBC 13–18% (KEYNOTE-522, manuscript ref. 7). These comparisons support clinical plausibility but should not be interpreted as direct endpoint-matched external validation because trial populations, treatment eras, and outcome definitions differ from this study cohort. The event ranges are clinical contextual comparators, not SEER survival statistics and not denominator-matched recurrence benchmarks.

#### Reproducibility Appendix: Analysis Environment

R version 4.6.0 (2026-04-24)

Platform: aarch64-apple-darwin23

Running under: macOS Tahoe 26.6.2

Core packages:

arrow 24.0.0 · dplyr 1.2.1 · tidyr 1.3.2 · lubridate 1.9.5

survival 3.8-6 · cmprsk 2.2-12 · readr 2.2.0 · stringr 1.6.0 · scales 1.4.0 · glue 1.8.1 · purrr 1.2.2

Backend: Arrow and dplyr for all cohort, endpoint, and analysis steps. The original master table, including the derivation of staging progression dates, was built in R 4.5.2 with arrow for patient-level joins and the R duckdb package for medication queries (DuckDB version not recorded for that build). Staging, recurrence and sensitivity queries for the final analyses used R 4.6.0 with the R duckdb package (1.5.4.2). The independent medication-defined cohort rebuilds (Supplementary Section S7) used DuckDB 1.5.6 (Python). Python data handling used pyarrow 24.0.0 and pandas 3.0.2.

All parquet I/O via arrow::read_parquet() and arrow::open_dataset().

Code availability: analysis code is held at https://github.com/haclab-emory/concertai-bc-harmonization; it is available to reviewers on request and will be made public, with a Zenodo DOI, at publication. Analysis code was written and reviewed with assistance from Claude (Anthropic); all code was run, checked and validated by the authors.

### SUPPLEMENTARY METHODS

#### S1. Data Harmonization Pipeline

**Study design and data provenance.** This was a retrospective observational cohort study and was not registered. Data were extracted by ConcertAI in July 2025 (latest recorded date 27 July 2025); index diagnoses span 1948 to July 2025, with 87.5% of Denominator A diagnosed in 2010 or later. ConcertAI linked electronic health record, claims and mortality sources at the patient level; no further linkage was performed in this study. Structured biomarker records report test results but not assay platform, antibody clone or in situ hybridization details. Patients with missing molecular subtype or baseline stage, and for the Fine-Gray model missing nodal status, were excluded (complete-case analysis); the missingness mechanism was not formally assessed. Pathway rules and stage-concordance flags were reviewed by oncologists (R.B.P., with input from M.C.).

A standardized seven-step pipeline was applied to the ConcertAI RWD360® dataset: (1) automated ingestion from oncology EHR systems; (2) staging and molecular subtype classification from structured fields (rule-based standardization of staging, biomarker and receptor result values); (3) treatment pathway flag assignment (from reconstructed lines of therapy); (4) stage-concordance screening including CDK4/6 stage-discordance checks and a 33-test sanity-check suite; (5) feature engineering (age, palliative radiation proxy, surgery proxy); (6) competing-risks framework for recurrence accounting for death; and (7) internal consistency checks, sensitivity analyses, and external clinical contextualization against published comparators.

All code is version-controlled in Git. Reproducibility confirmed across platforms: Python 3, R 4.6.0 (arrow 24.0.0, dplyr 1.2.1, survival 3.8-6, cmprsk 2.2-12).

The clinical data framework produces a modular, joinable feature architecture designed for downstream machine learning integration. The harmonized patient-level master table serves as the clinical backbone, one row per patient, containing subtype, stage, node status, recurrence endpoint, and administrative follow-up fields. Four satellite files join to the master at analysis time: therapy flags, line-of-therapy regimen, metastatic-intent proxy, and BRCA linkage. The feature taxonomy covers four classes: clinical (AJCC stage, molecular subtype, nodal status), therapy exposure (class flags, surgery timing, LOT1/LOT2 regimen strings), outcome (v3/v4 recurrence flags, competing-risks event type), and multimodal linkage (BRCA mutation status from whole-exome sequencing, ~1,500 patients), detailed further in eFigure 1. The denominator framework (the full cohort of 942,124, Denom A of 272,925, KM-eligible Denom A of 272,285 for recurrence time-to-event estimates, and the metastatic LOT cohort of 10,140) functions as a built-in cohort-separation design for machine learning model development, ensuring population-level estimates, treatment-prevalence figures, and survival model training sets each operate on a separately defined denominator level.

#### S2. Staging and Molecular Subtype Classification, and Treatment Classification

Node status (N0 vs N1+): Sourced from structured TNM fields in the EHR with multi-source validation. Molecular subtype classification hierarchy: HR+/HER2− (ER-positive and/or PR-positive on the most recent recorded ER and PR results, HER2-negative), HER2+ (any HER2 test result recorded as positive or an IHC score of 3+, regardless of hormone-receptor status; IHC 0, 1+ or 2+ with no positive result recorded is classed as HER2-negative), TNBC (ER-, PR- and HER2-negative). Structured fields were used throughout; no free-text clinical notes or pathology-report text were processed. Patients without available biomarker information were retained in the overall cohort but excluded from subtype-specific analyses.

Treatment class flags were assigned by string detection against curated drug name lists: chemotherapy (doxorubicin, cyclophosphamide, docetaxel, paclitaxel, carboplatin, cisplatin, capecitabine, eribulin, gemcitabine, vinorelbine), HER2-directed therapy (trastuzumab, pertuzumab, tucatinib, neratinib, lapatinib, ado-trastuzumab emtansine, fam-trastuzumab deruxtecan), endocrine therapy (aromatase inhibitors: letrozole, anastrozole, exemestane; SERM: tamoxifen; SERDs: fulvestrant, elacestrant), immunotherapy (pembrolizumab, atezolizumab, nivolumab, durvalumab), CDK4/6 inhibitors (palbociclib, ribociclib, abemaciclib), and PARP inhibitors (olaparib, talazoparib, niraparib, rucaparib). Endocrine class combinations for HR+/HER2− patients were further collapsed to AI, SERM, SERD, and CDK4/6-inhibitor-combination labels. Regimens were separately classified by timing relative to the first recorded surgery date (pre-surgery, post-surgery, same-day, or no record) and assigned to subtype-specific named pathway categories (7 for HER2+, 9 for HR+/HER2− and 14 for TNBC) using ordered conditional logic.

#### S3. Stage-Concordance Screening Results

CDK4/6 inhibitor stage discordance: The deduplicated palbociclib/ribociclib screen in the metastatic LOT cohort identified 252 unique stage-discordant patients among 547 unique screened patients (46.1%): 240 with Stage IV/M1 records and 12 with metastatic-intent proxy signal only. Per-drug confirmed counts were palbociclib n=176 and ribociclib n=80; these are not additive because four stage-discordant patients appeared in both per-drug screens. Stage-stratified sensitivity: stage discordance affected <0.13% of analytic cohort. Reported with stage-discordant patients retained (conservative) and excluded (upper-bound). Applying the identical screen to first-line regimens in the medication-defined HR+/HER2− cohort (N = 134,231) identified 342 stage-discordant patients among 984 palbociclib/ribociclib-screened patients (34.8%): 324 with Stage IV/M1 records and 18 with the metastatic-intent proxy only. Per-drug counts were 243/653 for palbociclib and 105/347 for ribociclib. Because stage discordance and the recurrence endpoint draw on related staging and metastatic-intent signals, this comparison is a plausibility check, not independent validation.

Capecitabine first-line screen (TNBC, n=160): Represents 10.4% of TNBC patients in the metastatic LOT cohort (160/1,532). Capecitabine is non-standard TNBC first-line monotherapy; flagged for community practice heterogeneity or data quality. Timing was consistent with adjuvant intent in most cases, with 8.8% showing a clinically atypical pre-surgery pattern. Recommendation: sensitivity analysis excluding capecitabine.

Additional screen detail (moved from the main text): Among stage-discordant patients in the metastatic LOT cohort, those with an evaluable recurrence endpoint had a recurrence rate of 76.8% (n = 203); the remaining 49 had no endpoint because they were metastatic at diagnosis. Among stage-discordant patients with an evaluable recurrence endpoint, recurrence was 71.5% (n = 263), compared with fewer than 11 events (<1.6%) among the 642 screened patients without a stage discordance signal and 2.6% in the background medication-defined cohort; the other 79 stage-discordant patients were metastatic at diagnosis and have no endpoint. Ribociclib with an aromatase inhibitor received FDA approval for adjuvant treatment of high-risk stage II–III HR+/HER2− early breast cancer in September 2024 (NATALEE (manuscript ref. 11)); ribociclib started after that date in a patient recorded as early-stage may be guideline-concordant adjuvant use. A regimen-splitting check for HER2+ patients identified zero confirmed line-of-therapy misassignments.

Sanity check suite (33 tests): 31 passed. Failures: 1 ordering check (4,124 patients with a second-line record but no first-line record within the first-line window), 1 tolerance-band check (palbociclib first-line early-stage count 409 versus an expected approximately 155).

### SUPPLEMENTARY RESULTS

#### S4. Recurrence Endpoint Supporting Evidence

The v3 endpoint is a structured-field proxy for metastatic recurrence; v4 adds all-cause death as a sensitivity analysis. Neither has been compared with chart-abstracted recurrence. Supporting evidence is summarized in eTable S-REC1. The mortality model used KM-eligible Denominator A (N = 272,285; 46,999 all-cause deaths), distinct from the node-known Fine–Gray cohort (N = 247,894; 35,828 deaths without recurrence counted as competing events), with v3 status as a time-varying covariate and subtype, nodal status (including unknown), diagnosis year, minimum possible age and suppressed-birth-year status as adjustment variables. The follow-on comparison used 4,372 staging-progression-only events, defined by a staging signal without the LOT2, metastatic-proxy or late-radiation overlay flags used in that analysis. Controls were selected without replacement on subtype, recorded AJCC stage, nodal status and diagnosis year, with follow-up extending at least 180 days beyond the assigned comparison date. Controls were found for 4,239 events, but the reported event arm retained all 4,372 events; the percentages are therefore descriptive comparisons, not estimates from a complete paired sample. Medication outcomes were qualifying medication start records after the reference date, not confirmation of a new regimen or metastatic intent.

The medication panel comprised palbociclib, ribociclib, abemaciclib, fulvestrant, everolimus, alpelisib, inavolisib, capivasertib, elacestrant, capecitabine, eribulin, gemcitabine, vinorelbine, ixabepilone, sacituzumab govitecan, trastuzumab deruxtecan, trastuzumab emtansine, tucatinib, lapatinib, neratinib, olaparib, talazoparib, datopotamab deruxtecan, patritumab deruxtecan and margetuximab. Palliative care was defined by a care-plan intent of “Palliative intent” with a treatment-plan start date within 180 days after the reference date. Because several panel agents have adjuvant indications and start records may represent ongoing therapy, the medication comparison is interpreted as a subsequent care pattern rather than confirmed metastatic treatment.

The staging sensitivity re-derived the staging-progression component from records with structured-EHR provenance, with inherited v2 and metastatic-proxy components unchanged. Recomputation with all staging rows reproduced the stored staging-progression component exactly and the primary 10,014 v3 events. This tests robustness to restriction of one endpoint component; it does not establish the provenance of every endpoint input.

LOT2 initiation is a defined candidate in the inherited v2 algorithm. In the stored master table, however, stored v2 event sources were staging (18,100) or radiation (5,163); none was attributed to chemotherapy/LOT2, surgery or death. Dropping allowable-switch-only LOT2 starts therefore removed no stored v3 events in Denominator A or across all stages and left KM estimates unchanged. This finding applies to the stored master table and does not imply that LOT2 cannot affect v3 in other builds.

Late radiation is the least specific inherited signal. Radiation-only events were defined as v3 events whose driver was an inherited v2 signal sourced from radiation at least 365 days after diagnosis, with no qualifying staging-progression or metastatic-proxy signal: 4,240 events across all stages, of which 1,920 were in KM-eligible Denominator A (19.2% of 10,014 v3 events); fewer than 11 patients whose only staging record fell within 14 days of diagnosis (below the progression buffer) are included. The median interval from diagnosis to the qualifying radiation was 932 days (IQR, 447–2,564) across all stages, and 55.7% occurred more than two years after diagnosis. A breast-specific surgery anchor was present for 19.4%. The radiation table has no field distinguishing curative from palliative intent; recorded treatment sites were mostly breast, chest wall and supraclavicular, with a minority at distant sites such as pelvis and brain. Mortality and follow-on care were compared using the designs described above, with matched non-event comparison dates. In the sensitivity analysis the radiation source was removed from the inherited v2 component, patients whose only signal was radiation were treated as non-events, and other patients kept their earliest remaining signal date (Denominator A and all stages; five- and ten-year Kaplan–Meier estimates; HR+/HER2− N1+ versus N0 Fine-Gray model with the Table 4 specification). Radiation-only events carried a weaker association with mortality and less follow-on care than staging-progression events, consistent with a mixture of metastatic recurrence and locoregional, delayed or reconstruction-related radiation; v3 is therefore treated as a primary proxy whose absolute rates depend on this signal.

The exploratory date-spread calculation used all-stage v3 events with at least two available dates among staging, LOT2 and metastatic-proxy candidates (n = 14,473). The median spread was 274 days (IQR, 108–701); 8.4%, 21.1% and 38.6% were within 30, 90 and 180 days, respectively. The overall calculation retained available dates even when they did not meet the signal-specific qualifying window and excluded radiation because no clean comparable date was available. It should not be interpreted as agreement among independent qualifying recurrence signals or as a measured error in the recurrence date.

##### eTable S-REC1. Supporting evidence for the v3 recurrence proxy

| Analysis | Population or specification | Result |
| --- | --- | --- |
| Mortality association | KM-eligible Denominator A; N = 272,285; 46,999 deaths | Time-dependent Cox HR 7.12 (95% CI 6.93–7.32) |
| Medication-panel start within 180 days | Staging-progression-only events: n = 4,372; selected controls: n = 4,239 | 31.9% versus 2.9% |
| Palliative care goal within 180 days | Same descriptive event/control comparison | 17.4% versus 0.8% |
| Late-radiation-only events: mortality association | Radiation ≥365 days after diagnosis as sole signal; n = 4,240 all stages; 1,920 (KM-eligible Denominator A)[a], 19.2% of v3 events | Time-dependent Cox HR 2.63 (95% CI 2.44–2.84), versus 8.15 for staging-progression-only events |
| Late-radiation-only events: follow-on care within 180 days | Same event and matched non-event design as above | Medication-panel start 18.1% versus 2.2%; palliative care goal 6.8% versus 0.7% |
| Staging sensitivity restricted to structured-EHR provenance | v2 and metastatic-proxy components unchanged | 9,973 versus 10,014 v3 events; 41 removed (0.4%) |
| Event-date shifts | Staging sensitivity restricted to structured-EHR provenance | 36 dates later; median +29 days (IQR 12–196) |
| Five-year v3 KM estimates | Primary → staging restriction to structured-EHR provenance | HR+/HER2−: 2.12% → 2.11%; HER2+: 3.38% → 3.35%; TNBC: 4.18% → 4.17% |
| Five-year v4 KM estimates | Primary → staging restriction to structured-EHR provenance | HR+/HER2−: 8.93% → 8.92%; HER2+: 10.38% → 10.38%; TNBC: 17.76% → 17.76% |
| Available candidate-date dispersion | All-stage v3 events with ≥2 available candidate dates; n = 14,473 | Median spread 274 days; 21.1% within 90 days |
| Allowable-switch-only LOT2 sensitivity | Stored master table; Denominator A and all stages | 0 stored v3 events removed; KM unchanged |
| Sensitivity excluding the radiation source | Denominator A; radiation-only patients treated as non-events; other patients keep earliest remaining signal | v3 events 8,094 versus 10,014 (1,920 fewer) |
| Five-year v3 KM estimates, radiation source excluded | Primary → radiation source removed | HR+/HER2−: 2.12% → 1.63%; HER2+: 3.38% → 2.74%; TNBC: 4.18% → 3.38%. Ten-year: 3.97% → 3.21%; 5.45% → 4.58%; 6.11% → 5.09% |
| Five-year v4 KM estimates, radiation source excluded | Primary → radiation source removed | HR+/HER2−: 8.93% → 8.52%; HER2+: 10.38% → 9.89%; TNBC: 17.76% → 17.24% |

| Analysis | Population or specification | Result |
| --- | --- | --- |
| HR+/HER2− N1+ versus N0 Fine-Gray SHR | Table 4 specification; reconstruction baseline 2.85 (95% CI 2.68–3.03; published 2.793) → radiation source removed | 3.29 (95% CI 3.06–3.53) |

**HR = hazard ratio; SHR = subdistribution hazard ratio; KM = Kaplan–Meier. These analyses assess clinical plausibility and robustness, not accuracy against an abstracted recurrence reference. The medication comparison retains unmatched event patients and includes drugs with adjuvant indications. Candidate-date dispersion is exploratory and includes dates outside qualifying windows. Late radiation cannot distinguish locoregional recurrence, delayed adjuvant or reconstruction-related treatment, or a second primary from metastatic recurrence; the radiation-excluded rows show the sensitivity of v3 to this signal. See S4 for model adjustment, selection rules and component definitions. [a]Radiation-only events are defined by qualifying signals; fewer than 11 patients whose only staging record fell within 14 days of diagnosis (below the progression buffer) are included.**

#### S5. Extended Comparisons with Published Data

NCDB treatment-pattern comparators were drawn from Zeidman et al. for HR+/HER2− and HER2+ disease and Rogers et al. for TNBC (manuscript refs. 22–24). Long-term recurrence context by nodal burden was drawn from the EBCTCG analysis by Pan et al. (ref. 21). Trial-derived event ranges from TAILORx, APHINITY, and KEYNOTE-522 were used only for contextual clinical plausibility rather than direct endpoint-matched validation. CDK4/6 inhibitor use could not be benchmarked against a directly comparable community-wide adoption estimate; the Tolaney et al. analysis (ref. 28) describes abemaciclib treatment gaps in a narrower node-positive, high-risk eligible population.

#### S6. Extended Fine-Gray Model Interpretation and Sensitivity Analyses

In the HR+/HER2− subgroup, the node-positive versus node-negative subdistribution hazard ratio was 2.793 (95% CI 2.627–2.970), directionally consistent with the substantially higher long-term recurrence risk associated with node-positive disease reported by the EBCTCG. The pooled all-subtype estimate of 2.659 (95% CI 2.532–2.793) was similar in magnitude but should not be interpreted against an exact EBCTCG hazard-ratio range, because a directly matching 2.7–3.5× N1+/N0 range was not verified from the cited publication. Molecular subtype subdistribution hazard ratios for HER2-positive (1.257, 95% CI 1.181–1.338) and triple-negative (1.479, 95% CI 1.383–1.582) disease relative to HR+/HER2− are clinically sensible and align with known biology.

TAILORx intermediate-risk N0 HR+ patients had approximately 7% DFS events at 9 years; our estimated HR+ N0 5-year v3 rate of approximately 1.0% is consistent with this trajectory, given that distant recurrence accounts for roughly half of DFS events in low-risk N0 HR+ disease and most occur after 5 years.

Diagnosis year was independently associated with lower recurrence risk in both the full-cohort model (SHR 0.965/year, 95% CI 0.962–0.968) and the HR+/HER2− subgroup model (SHR 0.963/year, 95% CI 0.959–0.967), representing a secular decline in recurrence hazard of approximately 3.6% per year of diagnosis (SHR 0.964/year, averaged across models). This trend is consistent with treatment intensification observed across the study period (68.9% of Denominator A diagnosed in 2015 or later), including rising CDK4/6 inhibitor and immunotherapy adoption, though it cannot be attributed to a single intervention given the observational design.

NACT rates in the primary analysis use the general-procedure surgical anchor, consistent with the main manuscript framing. A breast-specific surgical anchor, restricted to genuine breast operative procedures, is available as a sensitivity comparison. Using the same full-LOT1 denominator (metastatic LOT cohort, N = 10,140), pre-surgery (proxy neoadjuvant) rates under the breast-specific anchor are 6.6% (HR+/HER2−), 12.5% (HER2+), and 13.9% (TNBC), lower than the general-anchor rates because only 24–26% of patients across subtypes have a documented breast-specific surgery record. Restricting further to only the subset of patients with a documented breast-specific surgery record yields substantially higher apparent pre-surgery proportions (25.3%, 51.6%, and 54.8%, respectively); given the anchor's limited and likely non-random coverage, this subset estimate should be treated as exploratory rather than a corrected population rate, not as a replacement for the rates above. Both anchors are retained here for reviewer comparison; see Supplementary Methods S2 for treatment-timing classification and S3 for screen methodology.

Age-suppression sensitivity (Fine-Gray): as part of the data provider's de-identification practice (manuscript Section 2.7), birth year is not released for patients aged 80 or older (25.3% of the full cohort; 20.3% of Denominator A); for these patients only a lower bound on age is available. The models in Table 4 entered age as computed from the recorded birth year. In a sensitivity model (the survival package finegray function with a weighted Cox model on a 30-day time grid, which reproduces the published subdistribution hazard ratios to within 0.002), age was set to the cohort mean of the non-suppressed patients for those with a suppressed birth year and a suppressed-birth-year indicator was added. Full cohort ($N = 247,894$): HER2+ 1.260 (1.184–1.341), TNBC 1.483 (1.387–1.586), N1+ vs N0 2.667 (2.540–2.801), age per year 1.002 (0.999–1.005), suppressed-birth-year indicator 0.960 (0.905–1.019, $p = 0.18$), diagnosis year 0.964 (0.961–0.967). HR+/HER2− subgroup ($n = 178,493$): N1+ vs N0 2.803 (2.636–2.981), age 1.002 (0.998–1.006), suppressed-birth-year indicator 0.919 (0.854–0.989, $p = 0.024$), diagnosis year 0.961 (0.957–0.965). Nodal and diagnosis-year estimates moved by at most 0.009 and 0.002 respectively and no conclusion changed.

#### S7. Independent Medication-Defined First-Line Therapy Cohort

To quantify the selectivity of the metastatic LOT cohort (LOT1-LoT) and characterise the treated early-stage population, first-line therapy was reconstructed from the structured RWD360® medication table, independent of the metastatic LOT (LOT1-Rx). For each Denominator A patient, the earliest systemic anti-cancer agent 0–365 days after diagnosis was identified (curated breast-cancer drug list, below; supportive care, bone-modifying agents, hormone-replacement/contraceptives, and other-cancer antineoplastics excluded). The first-line regimen comprised agents within 60 days of the first (30/90-day windows gave materially identical class assignments). The same six therapy-class definitions used for LOT1-LoT (Methods 2.5) were applied, so differences reflect cohort composition, not classification.

LOT1-Rx identified ≈183,600 patients (67.3% of Denominator A) versus 10,140 (3.7%) for LOT1-LoT; only 8.2% of early-stage patients appeared in the metastatic LOT at any line. Of the 10,140 LOT1-LoT patients, 9,643 (95%) were confirmed within LOT1-Rx (median first-therapy-date difference 0 days). The structured (closed) medication table was primary (the source from which the recurrence endpoint and therapy flags were built); a claims-derived table under-captured clinic-administered intravenous agents (≈17–25% of structured counts for trastuzumab, doxorubicin, paclitaxel, pembrolizumab) and was used only as a sensitivity analysis, under which all findings held.

##### eTable S-LOT1a

| Subtype | Therapy class | LOT1-LoT % | LOT1-Rx % |
| --- | --- | --- | --- |
| HR+/HER2− | Endocrine alone | 41.6 | 72.5 |
| HR+/HER2− | Chemotherapy | 42.4 | 23.9 |
| HR+/HER2− | Endocrine + CDK4/6 inhibitor | 10.6 | 1.1 |
| HER2+ | Chemotherapy + HER2-directed | 55.0 | 68.6 |
| HER2+ | HER2-directed alone | 15.4 | 4.3 |
| HER2+ | Endocrine | 8.1 | 14.6 |
| TNBC | Chemotherapy | 68.7 | 77.4 |
| TNBC | Chemotherapy + immunotherapy | 19.5 | 17.7 |

**eTable S-LOT1a. First-line therapy class by subtype in the metastatic LOT cohort (LOT1-LoT) and the medication-defined cohort (LOT1-Rx).** Denominator A = early-stage (Stage I–III), defined-molecular-subtype cohort ($N = 272,925$). LOT1-LoT = metastatic LOT cohort (line 1; first line 0–365 days after diagnosis; $N = 10,140$). LOT1-Rx = independent, medication-defined cohort (earliest systemic anti-cancer agent 0–365 days after diagnosis, from the structured RWD360® medication table; $N = 183,642$). Cells are the percentage of each cohort’s subtype-specific denominator (columns 3–4), computed with the identical six therapy-class definitions used in the main analysis (Methods 2.5). CDK4/6 = cyclin-dependent kinase 4/6 inhibitor; HR = hormone receptor; TNBC = triple-negative breast cancer.

##### eTable S-LOT1b

| Metric | LOT1-LoT | LOT1-Rx | Note |
| --- | --- | --- | --- |
| Neoadjuvant chemo, HR+/HER2− | 8.3% | 6.0% | general surgical anchor |
| Neoadjuvant chemo, HER2+ | 11.1% | 16.4% | general surgical anchor |

| | | | |
|---|---|---|---|
| Neoadjuvant chemo, TNBC | 13.1% | 18.7% | NCDB cT1–2N0M0 benchmark 26.9% (manuscript ref. 24); population not matched |
| Metastatic signal, CDK4/6 (HR+) | 38.1% | 24.5% | staging M1/IV or met-intent proxy |
| Metastatic signal, non-CDK4/6 (HR+) | 10.8% | 2.1% | ~5× enrichment in LOT1-LoT |
| Second-line recorded, HR+/HER2− | 71.6% | 45.1% | LOT2 (proxy for LOT1-Rx) |

**eTable S-LOT1b. Neoadjuvant-chemotherapy and metastatic-signal validation, by cohort.** Cohorts defined as in eTable S-LOT1a. Neoadjuvant-chemotherapy rate = percentage of the cohort receiving pre-surgery chemotherapy, timed against the general-procedure surgical anchor; this anchor is descriptive and not a validated treatment-intent flag (Supplementary Section S8.2). Metastatic signal = presence of any of a Stage IV/M1 staging record, a metastatic-intent-therapy proxy, or a metastatic-at-diagnosis flag (structured records only; a lower bound). Second-line recorded = proportion with a documented second line (line 2 for LOT1-LoT; a new-agent medication proxy for LOT1-Rx, interpreted as directional). SHR = subdistribution hazard ratio; NCDB = National Cancer Database.

Nodal specification check (independent of the above): the primary Fine-Gray gives HR+/HER2− nodal SHR 2.793 on Denominator A (≈2.6 in LOT1-Rx).

##### eTable S-LOT1d

| Metric | Denominator A | LOT1-LoT | SEER (published) |
|---|---|---|---|
| HR+/HER2− | 72% | 62.5% | ~73% |
| HER2+ | 16% | 22.4% | ~15% |
| TNBC | 12% | 15.1% | ~12% |
| Median age at diagnosis | 60 | 57 | ~62 |
| White / Black | 70.6 / 10.1% | — | ~76 / ~12% |

**eTable S-LOT1d. Cohort representativeness vs published SEER breast-cancer statistics.** Cohorts as above. SEER = Surveillance, Epidemiology, and End Results program; SEER values are published summary statistics (molecular subtype: Howlader et al., J Natl Cancer Inst 2014, PMID 24777111; median age and race: SEER Cancer Stat Facts — Female Breast Cancer), not a SEER*Stat extract generated here. Subtype cells are the percentage of each column’s cohort; “—” = not reported for the metastatic LOT cohort. Median age uses the minimum possible age for patients with a suppressed birth year (20.3% of Denominator A and 11.9% of LOT1-LoT), so the Denominator A median is accurate to within one year (60–61). Denominator A race includes 9.8% with unknown race (structured-EHR capture), which lowers the White/Black percentages relative to SEER. SEER cannot validate recurrence or systemic-therapy adoption rates because base SEER captures neither.

SEER figures are published summary statistics (Howlader et al., JNCI 2014; SEER Cancer Stat Facts), not a SEER*Stat extract. Denominator A subtype and age track the SEER population; the metastatic LOT cohort is enriched for HER2+/TNBC. SEER cannot validate recurrence or systemic-therapy rates.

Anti-cancer drug list (LOT1-Rx). Included — Endocrine: tamoxifen, toremifene, anastrozole, letrozole, exemestane, fulvestrant, elacestrant; LHRH: leuprolide, goserelin, triptorelin; HER2-targeted: trastuzumab, pertuzumab, lapatinib, neratinib, tucatinib, margetuximab, ado-trastuzumab emtansine, fam-trastuzumab deruxtecan, datopotamab deruxtecan, patritumab deruxtecan, hyaluronidase combinations; CDK4/6: palbociclib, ribociclib, abemaciclib; PI3K/AKT/mTOR: everolimus, alpelisib, inavolisib, capivasertib; Immunotherapy: pembrolizumab, atezolizumab; PARP: olaparib, talazoparib; Antibody-drug conjugate: sacituzumab govitecan; Cytotoxic chemotherapy: paclitaxel, nab-paclitaxel, docetaxel, doxorubicin (incl. liposomal), epirubicin, cyclophosphamide, carboplatin, cisplatin, capecitabine, fluorouracil, gemcitabine, eribulin, vinorelbine, ixabepilone. Flagged (sensitivity only): methotrexate. Excluded: supportive care, bone-modifying agents, hormone-replacement/contraceptives, and antineoplastics specific to other cancers.

#### eFigure S-LOT1

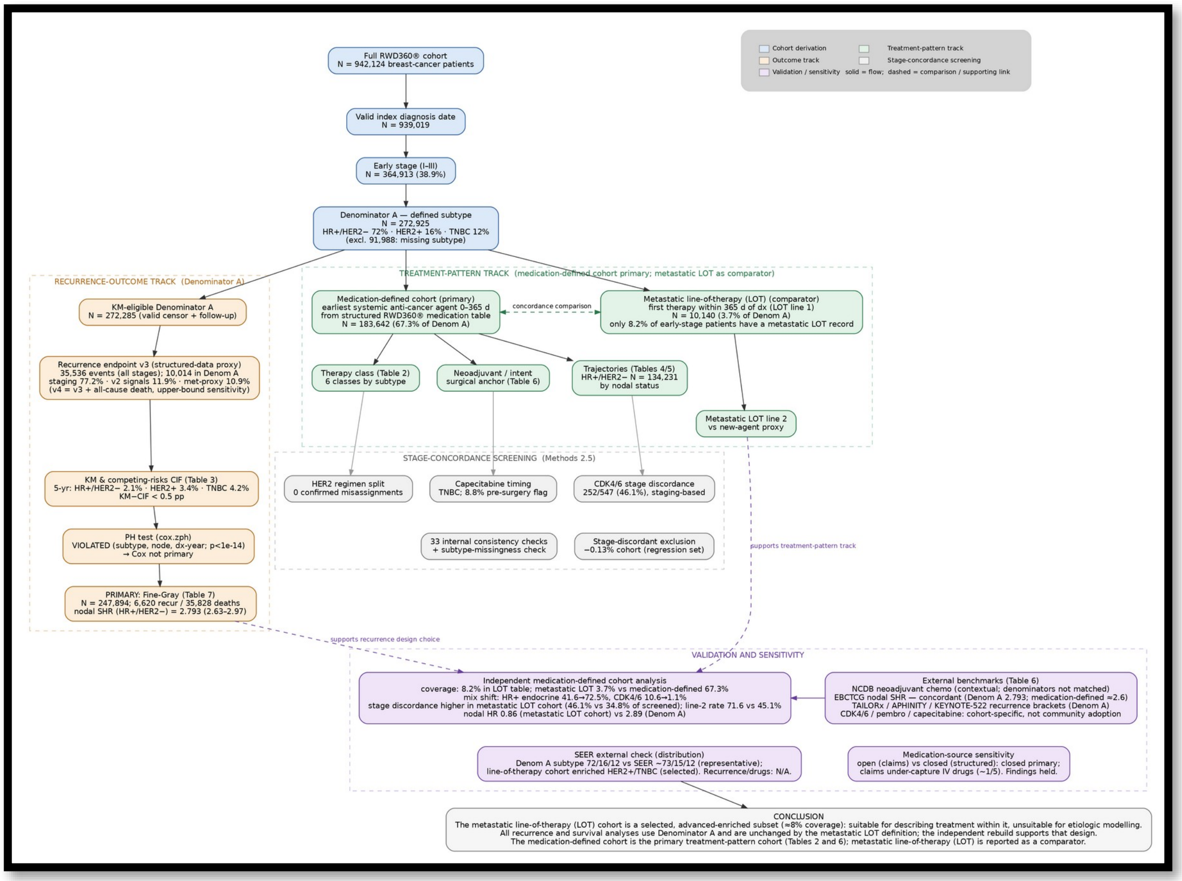


**eFigure S-LOT1. Study pipeline and validation overview.** (a) Cohort derivation from the full RWD360® population (N = 942,124) to Denominator A (early-stage, defined molecular subtype; N = 272,925). (b) Recurrence analysis on KM-eligible Denominator A (N = 272,285): the v3 structured-data recurrence proxy with its signal composition, Kaplan–Meier estimates, and the primary Fine–Gray model; v4 adds all-cause death as a sensitivity analysis. (c) Treatment-pattern analysis in the primary medication-defined cohort (N = 183,642), with the metastatic LOT cohort shown as a comparator. (d) Supporting checks: stage-concordance screens (CDK4/6 stage discordance 252/547 in the metastatic LOT screen and 342/984 in the medication-defined screen), cohort and source sensitivity, and external contextualization. Recurrence is a structured-data proxy and has not been validated against chart-abstracted recurrence.

### S8. Extended Methods and Results (moved from the main text)

This section holds extended methods, results and discussion moved from the main text to meet the journal word limit, together with three tables moved from the main text (eTables 6 to 8). Some overlap with the main text and with Sections S1 to S7 is retained for completeness. Text is taken verbatim from the earlier full-length draft except that section, table and reference numbers were updated to the final manuscript numbering; references to the main text are labelled as such, and citations are given as manuscript reference numbers.

#### S8.1 Data source and cohort definitions (main text Sections 2.1 and 2.2)

Index diagnoses span 1948 to July 2025; 87.5% were in 2010 or later and 68.9% in 2015 or later. Information on demographics/diagnosis, medication, surgery/procedures, radiation, tumor biomarkers, and condition/problem lists was the main focus of our investigation.

Therapy lines were reconstructed in the primary analysis directly from the structured RWD360® medication data, anchored to the initial early-stage diagnosis (the medication-defined cohort: first line N = 183,642; second line N = 90,064, 49.0% of the first-line cohort; Supplementary Section S7). Patients with a metastatic LOT line 1 record within 0–365 days after diagnosis form the metastatic LOT cohort (N = 10,140; 3.7% of Denom A); 15,938 patients (5.8% of Denom A) have a line 2 record, of whom 7,647 are in the metastatic LOT cohort (75.4% of the 10,140 patients in that cohort have a recorded second line). The data provider assigns line numbers relative to its own per-patient index date using proprietary lineadvancement rules; the first line therefore does not necessarily start at diagnosis. The classification overlaps with a therapy-engaged subset of early-stage patients (8.2% of Denom A appear in the metastatic LOT at any line).

##### S8.2 Treatment pathway classification (main text Section 2.5)

First-line treatment pathways were characterized using three layers: therapy-class tagging via drug lists (six classes: chemotherapy, HER2-directed, endocrine, immunotherapy, CDK4/6 inhibitor (CDK4/6i), PARP inhibitor; full lists in Supplementary Methods S2); timing relative to the first recorded breast-specific surgery (pre-, post-, same-day, or no breast-specific surgery record), applied only to the HER2+ and TNBC pathway categories in main text Table 2 and used descriptively; HR+/HER2− pathway categories are defined by therapy class alone. The general-procedure surgical anchor was not used for these timing categories; it was retained for the neoadjuvant analyses in eTable 8 and compared against the breast-specific anchor in Supplementary Section S6. The third layer was assignment to subtype-specific pathway categories (7 for HER2+, 9 for HR+/HER2−, and 14 for TNBC) via ordered conditional logic per subtype.

##### S8.3 Recurrence endpoint construction (main text Section 2.6)

Version 2 (v2) defined additional candidates including a new chemotherapy start at least 365 days after diagnosis (a second-line, LOT2, candidate) and late radiation (≥365 days post-diagnosis); in the stored master table, v2 events were attributed only to staging or radiation (Supplementary Section S4). Version 3 (v3) added a metastatic-intent therapy proxy: an agent with an established metastatic-line indication initiated ≥180 days post initial early-stage diagnosis; the 180-day buffer excludes adjuvant-setting use of dual-indication agents, and docetaxel was excluded from the proxy dictionary because, when it appears in the first line of therapy (LOT1) at ≥180 days ($n = 278$), it co-occurs with other chemotherapy in 100% of cases, indicating adjuvant rather than metastatic-intent use.

Locoregional recurrence, second primary cancers, and recurrences managed without a change in staging or systemic therapy cannot be reliably identified from these fields, and late radiation, which is directed mostly to locoregional sites, can enter the endpoint as a signal (main text Section 3.3). v3 is therefore a proxy for metastatic recurrence that may both miss and over-include events, not a lower or upper bound on true recurrence.

##### S8.4 Statistical analysis, model selection and sensitivity analyses (main text Section 2.7)

Continuous variables are reported as median (IQR) and categorical variables as counts (%). Cumulative recurrence incidence was estimated via the Kaplan–Meier method ($1 - \hat{S}(t)$) with Greenwood confidence intervals, reported at 5 and 10 years from index diagnosis. Because many patients died without documented recurrence, cumulative incidence was additionally estimated within a competing-risks framework treating death as the competing event; KM and competing-risks estimates differed by ≤0.26 percentage points across subtype strata (main text Table 3). Multivariable analysis used Fine-Gray competing-risks regression (manuscript ref. 12) (recurrence as the event of interest, death without recurrence as the competing event), with covariates of molecular subtype, nodal status, age at diagnosis, and diagnosis year; a subgroup model was fitted within HR+/HER2− disease. As part of the data provider's de-identification practice, which is more conservative than the HIPAA Safe Harbor threshold of 90 years, exact birth year is not released for patients aged 80 or older; these patients are represented in an age group of 80 years or older, so a lower bound on their age is known. The rationale for Fine-Gray over Cox regression is given in main text Section 2.7. Regression analyses were restricted to patients with known nodal status and not excluded by the CDK4/6 stage-concordance screening (cohort derivation in eTable 1). In a sensitivity analysis (Kaplan–Meier and Cox models), follow-up was left-truncated at the later of the index date and each patient's first active record in the data network (earliest encounter, medication, radiation or surgery date); patients with no active record ($n = 633$), and patients whose event or censoring preceded entry, were not at risk; the left-truncated analysis was repeated after restriction to diagnoses from 2010 onward. Two-sided $p<0.05$ was considered significant; analyses were descriptive/hypothesis-generating, with no multiple-comparison adjustment or imputation.

Supporting analyses assessed the clinical plausibility of v3 (Supplementary Section S4; eTable S-REC1). A time-dependent Cox model related v3 event status to all-cause mortality from index diagnosis, adjusting for subtype, nodal status, diagnosis year, minimum possible age and a suppressed-birth-year indicator. For events identified only by staging progression, the start of a drug from a panel and the recording of a palliative care goal (a treatment plan with palliative intent) within 180 days after the event date were assessed. Non-event controls were selected on subtype, stage, nodal status and diagnosis year, and the same 180-day window was applied from an assigned comparison date. A separate sensitivity analysis restricted the staging-progression component to records with structured-EHR provenance, leaving inherited v2 and metastatic-proxy components unchanged. A named sensitivity analysis removed the radiation source from the inherited v2 component: patients whose only signal was radiation at least 365 days after diagnosis were treated as non-events; other patients kept their earliest remaining signal date, and the Kaplan–Meier estimates (5 and 10 years) and the HR+/HER2− nodal Fine-Gray model were repeated. Mortality and follow-on care were also compared for these radiation-only events using the same designs. These analyses did not use an abstracted recurrence reference.

Proportional hazards assumptions were tested via Schoenfeld residuals (manuscript ref. 13) on the Cox model; significant violations were detected for molecular subtype, nodal status, and diagnosis year (all $p<10^{-14}$), alongside substantial competing mortality (35,828 deaths vs. 6,620 recurrence events). We therefore adopted Fine-Gray competing-risks regression (manuscript ref. 12) as the primary analysis because it treats death without recurrence as a competing event rather than as censoring. The proportional subdistribution-hazards assumption was not separately tested for the Fine-Gray model; the Schoenfeld-residual testing above applied to the Cox model only.

Kaplan-Meier estimates (1, 5, 10 years) used KM-eligible Denom A (N = 272,285), defined as the Denom A early-stage, defined-subtype cohort after excluding 640 patients without a valid censor date or positive follow-up time (median follow-up 2,538 days, reverse Kaplan–Meier); all-stages estimates (N = 371,817) are reported as a sensitivity analysis (eTable 4).

##### S8.5 Study population: cohort derivation, stage missingness and baseline stage (main text Section 3.1)

Of the full cohort, 939,019 had valid index diagnosis dates; 364,913 (38.9%) had assignable early-stage (Stage I–III) disease; and 272,925 had defined subtype after excluding 91,988 patients (25.2% of early-stage) with missing subtype documentation.

Stage missingness (57.4% of the full cohort) traced to two causes: no staging record in the source table (n = 409,714) or staging records whose earliest entry, used as baseline stage, carried no assignable stage I–IV (n = 131,345: no stage-group value, 65.9%; Stage 0 or in situ, 20.4%; Stage X, unknown or not applicable, 13.5%; non-breast staging systems, 0.2%). HER2+ prevalence in the medication-defined cohort (16.1%) modestly exceeds SEER estimates (13–15%) (manuscript ref. 17), plausibly reflecting network composition rather than error.

##### S8.6 Treatment patterns and HR+/HER2− treatment trajectories (main text Section 3.2)

Diagnosis years for the medication-defined cohort are summarized in main text Table 1 (before 2013, 11.2%; 2013–2017, 30.3%; 2018–2020, 25.5%; 2021 or later, 32.9%); index diagnosis dates in Denominator A, which contains this cohort, range from 1948 to July 2025, with 68.9% in 2015 or later. Antibody-drug conjugate-based therapy (1.0%, n = 291) was verified directly against the drugs field. Antibody-drug conjugate-based regimens accounted for a further 0.1% (n = 20). Anthracycline-based, taxane/platinum and pembrolizumab regimens without a documented breast-specific surgery record accounted for 65.7% of TNBC patients combined (main text Table 2; 6,901+4,004+2,126 = 13,031/19,830), which largely reflects the limited availability of breast-specific surgical records (approximately 30% of patients) and may also reflect deferred surgery, palliative-intent care, or care received outside the ConcertAI network.

Full end-to-end treatment trajectories were reconstructed for 134,231 HR+/HER2− patients in the medication-defined cohort, stratified by nodal status to contextualize against TAILORx (N0) (manuscript ref. 18) and RxPONDER (N1+) (manuscript ref. 19). Most trajectories were endocrine-therapy-based (surgery then endocrine therapy [adjuvant] 52.7%; endocrine therapy with no surgery date recorded 19.9%); 16.2% received surgery then chemotherapy with no documented endocrine therapy and 8.3% chemotherapy alone. Chemotherapy-containing trajectories were more frequent in node-positive disease (adjuvant chemotherapy: N1+ 32.1% vs N0 9.5%). “No surgery” denotes no surgery date recorded under the general surgical anchor. eTable 6 presents full trajectory frequencies by nodal status; eTable 7 summarizes chemotherapy use in a simplified 2×2 framing.

**eTable 6. HR+/HER2− treatment trajectories (N = 134,231) overall and by nodal status[a]**

| TREATMENT PATTERN | OVERAL | OVERALL | N0 | N0 % | N1+ | N1+ % |
| --- | --- | --- | --- | --- | --- | --- |

| | L N | % | n=88,493 | | n=34,959 | |
|---|---|---|---|---|---|---|
| Surgery → Chemotherapy (no ET)[b] | 21,783 | 16.2% | 8,434 | 9.5% | 11,207 | 32.1% |
| Surgery → ET | 70,689 | 52.7% | 54,294 | 61.4% | 11,111 | 31.8% |
| Chemotherapy only (no surgery) | 11,126 | 8.3% | 4,137 | 4.7% | 5,898 | 16.9% |
| ET only (no surgery) | 26,658 | 19.9% | 20,094 | 22.7% | 4,623 | 13.2% |
| Surgery → ET + CDK4/6 inhibitor | 960 | 0.7% | 250 | 0.3% | 619 | 1.8% |
| ET + CDK4/6 inhibitor (no surgery) | 500 | 0.4% | 94 | 0.1% | 351 | 1.0% |
| Surgery only (no systemic therapy) | 475 | 0.4% | 247 | 0.3% | 197 | 0.6% |
| No documented systemic therapy | 272 | 0.2% | 128 | 0.1% | 127 | 0.4% |
| Surgery → Chemotherapy + ET | 1,153 | 0.9% | 547 | 0.6% | 529 | 1.5% |
| Chemotherapy + ET (no surgery) | 560 | 0.4% | 253 | 0.3% | 262 | 0.7% |
| Other combination (chemo/ET/CDK4/6) | 55 | <0.1% | 15 | <0.1% | 35 | 0.1% |
| **STAGE-CONCORDANCE: CDK4/6-ONLY ANALYSIS (Metastatic LOT Screen)[1]** | | | | | | |
| CDK4/6 + ET monotherapy (no chemo) | | | | | | |
| Deduplicated palbociclib/ribociclib screen[2] | 547 | — | — | — | — | — |
| • Unique stage-discordant, total | 252 | 46.1% | — | — | — | — |
| – Stage IV/M1 record | 240 | 43.9% | — | — | — | — |
| – Met-proxy signal only | 12 | 2.2% | — | — | — | — |
| • No stage discordance signal detected (including patients flagged for review for a recurrence event only) | 295 | 53.9% | — | — | — | — |
| Recurrence rate plausibility check: | | | | | | |
| • Stage-discordant, Stage IV/M1 subgroup (n=240) | 75.4% recurrence (n = 191 evaluable) | | | | | |
| • Master early-stage | — | | | | | |
| • Background HR+/HER2− | 3.2% | | | | | |

a) Radiation timing relative to surgery could not be reconstructed (no radiation date field). b) Chemotherapy-without-endocrine-therapy trajectories (24.5% combined) were verified against two independently derived structured fields; both confirm absence of endocrine therapy. Superscripts 1 and 2 detail the CDK4/6 stage-concordance cross-check for this subgroup (main text Methods 2.4). Stage-concordance block values are from the metastatic LOT screen (screened denominator n = 547, not the medication-defined cohort); the identical screen on the medication-defined cohort is reported in main text Methods 2.4 and eTable 3. Recurrence rates are among patients with an evaluable endpoint; patients with de novo metastatic disease have no recurrence endpoint. Full breakdown in Supplementary Methods S3.

##### eTable 7. HR+/HER2− Treatment Strategy by Nodal Status. Simplified 2×2 breakdown: chemotherapy use and recurrence outcomes (medication-defined HR+/HER2− cohort, N = 134,231).

| Nodal Status | Chemotherapy | No Chemotherapy | Total |
|---|---|---|---|
| N0 | n=13,386 (2.4% recurrence) | n=75,107 (1.0% recurrence) | n=88,493 |
| N1+ | n=17,931 (4.7% recurrence) | n=17,028 (3.5% recurrence) | n=34,959 |
| Unknown nodal status | n=3,360 (13.0% recurrence) | n=7,419 (7.4% recurrence) | n=10,779 |

Chemotherapy exposure was expectedly associated with higher crude recurrence in each nodal stratum (N0 2.4% vs 1.0%; N1+ 4.7% vs 3.5%; unknown nodal status 13.0% vs 7.4%), consistent with physician-directed choice of chemotherapy in higher-risk disease (confounding by indication), and recurrence was higher in node-positive than node-negative disease within each treatment group. This unadjusted comparison should not be interpreted causally; formal comparison would require adjustment for age, tumor biology, comorbidity, follow-up, and competing risk. eTable 6 and eTable 7 serve different purposes: eTable 6 gives the full granular trajectory breakdown, while eTable 7 collapses this into a simplified chemotherapy-vs-no-chemotherapy framing aligned with the TAILORx/RxPONDER trials; the two are not expected to reconcile row-for-row.

##### S8.7 Recurrence outcomes: provenance and radiation sensitivity detail (main text Section 3.3)

Restricting the staging-progression component to staging records with structured-EHR provenance removed 41 of 10,014 v3 events (0.4%) and moved 36 event dates later (median, 29 days); five-year KM estimates changed by <0.03 percentage points across subtypes. Events identified only by radiation at least 365 days after diagnosis, with no qualifying staging-progression (at least 14 days after diagnosis) or metastatic-therapy signal (1,920 of 10,014 v3 events in KM-eligible Denominator A, 19.2%; median 932 days after diagnosis across all stages) were directed predominantly to locoregional sites and had weaker supporting evidence than staging-progression events: the time-dependent hazard ratio for death was 2.63 (95% CI 2.44–2.84) versus 8.15 for staging-progression-only events, and 18.1% versus 31.9% started a drug from the panel within 180 days. In a named sensitivity analysis removing the radiation source, KM-eligible Denominator A v3 events fell from 10,014 to 8,094 and five-year v3 cumulative recurrence from 2.1% to 1.6% (HR+/HER2−), 3.4% to 2.7% (HER2+) and 4.2% to 3.4% (TNBC).

##### S8.8 Stage-concordance screening and external contextualization (main text Section 3.4)

Stage-concordance screening (main text Methods 2.4; full detail in Supplementary Methods S3) showed negligible impact on primary estimates: CDK4/6 stage-discordance exclusions changed the cohort by only 0.13% (metastatic LOT exclusion set, 252/196,537) and by 0.28% when extended to the medication-defined screen (374/134,231, the union of the metastatic LOT exclusion set and the medication-defined screen within that cohort), and subtype missingness showed no large difference in stage-stratified crude recurrence rates (early-stage: 3.68% vs. 3.09%; late-stage: 73.3% vs. 73.4%). An independent metastatic-signal analysis corroborated the stage-discordance finding and its cohort dependence: first-line CDK4/6 recipients carried a metastatic staging or metastatic-intent-therapy signal in 38.1% of the metastatic LOT cohort versus 24.5% of the medication-defined cohort, and non-CDK4/6 patients in 10.8% versus 2.1% (eTable S-LOT1b).

##### eTable 8. External contextualization: medication-defined cohort estimates vs. NCDB community benchmarks and published clinical comparators

| Metric | This study | Benchmark | Source (PMID) | Assessment |
| --- | --- | --- | --- | --- |
| **Neoadjuvant chemotherapy rates (first chemotherapy before first general-procedure surgery date)** | | | | |
| HR+/HER2− NACT | 6.0% | 13.2–19.4% of chemotherapy-treated patients, clinical stage IIA–III, 2010–2015 (NCDB) (manuscript ref. 22) | 32740807 | Contextual; denominator not matched |
| HER2+ NACT | 16.4% | ~8.6% of chemotherapy- and anti-HER2-treated patients, cT1N0, 2010–2015 (NCDB) (manuscript ref. 23) | 33392839 | Contextual; denominator and stage not matched |
| TNBC NACT | 18.7% | 26.9% of all cT1–2N0M0 patients, 2014–2019 (NCDB) (manuscript ref. 24) | 37864105 | Contextual; node-negative cT1–2 population only |
| **Systemic therapy adoption** | | | | |
| CDK4/6i in HR+/HER2− | 1.7% | No directly comparable community adoption-rate benchmark identified | — | Not validated |
| Pembrolizumab in TNBC | 17.9% | No directly comparable population-level community adoption benchmark identified | LeVee et al. (manuscript ref. 20) provides contextual evidence of real- | Contextual clinical concordance; prevalence not externally validated |

| Metric | This study | Benchmark | Source (PMID) | Assessment |
| --- | --- | --- | --- | --- |
| | | | world pembrolizumab use, not a denominator-matched adoption rate | |
| Capecitabine post-neoadjuvant (TNBC) | 0.2% | CREATE-X established the clinical indication; no directly comparable community-wide uptake benchmark identified | 28564564 | Clinically concordant; prevalence not externally validated |
| Recurrence endpoint contextualization | | | | |
| HR+/HER2− recurrence, 5-yr | 2.1–8.9% | ~5–8% trial-derived event range | 29860917 | Contextually concordant; population and endpoint differ |
| HER2+ recurrence, 5-yr | 3.4–10.4% | ~7–11% trial-derived event range | 39259927 | Contextually concordant; population and endpoint differ |
| TNBC recurrence, 5-yr | 4.2–17.8% | ~13–18% trial-derived event range | 35139274 | Contextually concordant; population and endpoint differ |
| N1+/N0 Fine-Gray SHR, HR+/HER2− vs EBCTCG (manuscript ref. 21) | 2.793 (2.627–2.970) | Node-positive disease associated with substantially higher long-term recurrence risk | 29117498 | Directionally consistent; exact HR range not asserted |

NACT = neoadjuvant chemotherapy; RWD = real-world data; EBCTCG = Early Breast Cancer Trialists' Collaborative Group. The v3 endpoint is the primary structured-data proxy for metastatic recurrence and v4 adds all-cause death (sensitivity analysis, upper bound). Trial-derived event ranges from TAILORx, APHINITY, and KEYNOTE-522 support clinical plausibility but should not be interpreted as direct endpoint-matched external validation as trial populations, treatment eras, and outcome definitions differ from this study cohort. Source PMIDs: 29860917 (TAILORx), 39259927 (APHINITY), 35139274 (KEYNOTE-522), 29117498 (EBCTCG). See eTable 4 for all-stages sensitivity estimates and Supplementary Materials S6 for the surgical-anchor sensitivity comparison. Neoadjuvant and systemic-therapy rates are reported for the medication-defined cohort (N = 183,642). NACT is the share of all patients in the subtype whose first chemotherapy (within 365 days of diagnosis) preceded the first general-procedure surgery date. The corresponding metastatic-directed treatment comparator values are in eTables S-LOT1a, S-LOT1b and S-LOT1d. NCDB figures were derived on different denominators and populations and are shown for context only.

#### S8.9 Extended Discussion, Limitations and Future Directions (main text Section 4)

This study's central, specific contribution is a transparent approach to constructing a recurrence endpoint, which did not exist in the source data, built on a fully specified, reproducible harmonization framework. No curated disease-status field was available in this dataset from which recurrence could be read directly. The response-status columns present were null for all 1,084,056 surgery-domain records. Where that variable is unavailable, endpoint construction ceases to be a preprocessing step and becomes the analytic problem itself: we specify each contributing signal, reconstruct its composition empirically, and report its share of captured events. Staging progression drove 77.2% of the 35,536 v3 events, inherited v2 signals 11.9%, and the metastatic-intent proxy 10.9%. We generated the primary v3 proxy together with the death-inclusive v4 sensitivity estimate rather than a single point estimate. This suggests that a clinically plausible recurrence proxy can be constructed from native structured EHR data and an ML-ready signal-composition framework alone, without the cost and scale constraints of large-scale abstraction from unstructured records. Recurrence is documented largely in unstructured clinical notes;

therefore, our outlined framework for a transparent, reproducible structured-data endpoint is novel in a cohort of this size, where abstraction would be impractical. Our study is unique in that the endpoint construction, the denominator hierarchy, and the code are fully specified and reproducible here rather than described in prose.

Previous studies have derived recurrence from routine data using administrative algorithms validated against medical-record review (manuscript ref. 25) and rule-based EHR algorithms compared with manually curated recurrence (manuscript ref. 26). NLP workflows have also extracted progression from clinical notes and radiology reports in metastatic breast cancer (manuscript ref. 27); however, large-scale recurrence outcomes for early-stage disease remain an unmet need. Our contribution is the explicit specification of structured-field signals, their observed contributions and denominator-specific sensitivity analyses within a reusable harmonization framework. The mortality association, follow-on care patterns, and staging sensitivity restricted to records with structured-EHR provenance provide supporting evidence, but do not establish sensitivity, specificity or predictive values against an independent recurrence reference.

Most published analyses of real-world datasets in breast cancer are limited to endpoint-direct cohort, typically limited to stage or receptor subtype. Machine-learning applications instead require reusable, validated features and endpoints supporting multiple downstream questions without re-deriving cohort logic each time. In this study, we present the framework for ML-directed pipeline of a 942,124-record dataset, and uniquely evaluate this endpoint as primary objective of this study. Question-specific subcohorts and full-dataset harmonization are complementary, not competing, approaches.

The seven-step pipeline is the methodological core of this contribution: each step targets a specific source of bias or misclassification, including EHR schema validation, multi-source staging classification via systematic stage-concordance screening, competing-risks modeling of the endpoint, and external clinical contextualization.

Three lines of evidence support the framework's clinical plausibility. Treatment-pattern comparisons provided external checks on clinical plausibility, when comparable benchmarks were available. Although limited by different denominators and populations, NCDB figures provided context for the neoadjuvant-chemotherapy estimates. More specifically, CDK4/6, pembrolizumab, and capecitabine prevalence measures lacked directly denominator-matched community adoption benchmarks. The v3/v4 recurrence bracket was contextualized against published trial-derived event ranges from TAILORx, APHINITY, and KEYNOTE-522; these comparisons support clinical plausibility but should not be interpreted as direct endpoint-matched external validation as trial populations, treatment eras, and outcome definitions differ from this study cohort. The Fine-Gray subdistribution hazard ratio for nodal status in HR+/HER2− disease (2.793, 95% CI 2.627–2.970) provided an important external check on prognostic plausibility, which was directionally consistent with the substantially higher recurrence risk associated with node-positive disease reported by the EBCTCG (manuscript ref. 21). Taken together, these checks indicate clinically coherent outputs rather than harmonization artifacts, although they do not constitute external validation. That interpretation is meaningful only because it rests on independently screened data: the CDK4/6 stage-concordance screening (main text Methods 2.4) and accompanying 33-test sanity-check suite (Supplementary Section S3) indicated that a substantial share of apparent early-stage CDK4/6 use reflected misclassified metastatic disease, a precondition for using these outputs in downstream predictive modeling.

The benchmarking exercise also surfaces a persistent, expected gap between trial populations and routine practice. TNBC pembrolizumab-containing therapy (17.9%) and capecitabine adjuvant use (0.2%, a likely lower bound given the limited breast-specific surgical anchor) were clinically concordant with established treatment paradigms, but neither could be benchmarked against a directly comparable population-denominator community adoption estimate. CDK4/6 inhibitor use (1.7% of AI-treated HR+/HER2− patients) likewise could not be benchmarked against a directly comparable community-wide adoption estimate, given differences in denominator, drug scope, and treatment era from available real-world studies (manuscript ref. 28). These patterns reflect that community oncology practice, shaped by comorbidity burden, insurance access, and local protocols, is inherently more heterogeneous than associated trial populations.

#### Limitations

Treatment-era coverage concentrates before 2022, preceding subsequent CDK4/6 and immunotherapy approvals. The CDK4/6 inhibitor adoption rate among AI-treated HR+/HER2− patients (1.7%) reported here combines a mixed-era cohort and multiple agents with different regulatory histories; no external community-wide adoption benchmark matching this combined measure was identified, and this rate should not be interpreted as validated against published real-world estimates (manuscript ref. 28). No patient-level adherence data exist. Neoadjuvant versus adjuvant classification of HER2+ and TNBC pathways relies on a breast-specific surgical anchor that is available for only approximately 27–30% of patients in the medication-defined cohort; patients without a record are categorized as "no surgery documented," so timing-dependent categories are descriptive lower bounds rather than a validated treatment-intent flag. AJCC staging edition (7th vs. 8th) is not separately tracked, and staging heterogeneity across the diagnosis-year range (1948 to July 2025; 68.9% of Denominator A diagnosed in 2015 or later) cannot be ruled out. In KM-eligible Denominator A, 9.8% of patients first appeared in the data network more than a year after diagnosis (median 12.4 years for diagnoses before 2000), so early follow-up is unobserved for some patients; left-truncated and 2010-onward analyses gave consistent nodal, subtype and diagnosis-year findings. Stage-stratified external validation was not attempted. The recurrence endpoint was not validated against chart-abstracted recurrence, given no availability of recurrence data provided in this dataset. Supporting mortality, follow-on care, and sensitivity analyses assess clinical plausibility rather than diagnostic accuracy. For all-stage v3 events with at least two candidate event dates (n = 14,473), an exploratory comparison of the dates from the different signals (metastatic staging record, LOT2 start, and start of a metastatic-intent drug [the metastatic-proxy signal]) found a median spread of 274 days; 21.1% fell within 90 days. Dates were included even when they did not meet each signal’s qualifying window, so this comparison measures how far apart the signal dates are, not error against a true recurrence date. Late radiation is the least specific signal in the endpoint. In KM-eligible Denominator A, 1,920 of 10,014 v3 events (19.2%) were identified only by radiation at least 365 days after diagnosis, with no qualifying staging-progression or metastatic-therapy signal, predominantly at locoregional sites; this signal cannot distinguish locoregional recurrence, delayed adjuvant or reconstruction-related treatment, or a second primary from metastatic recurrence. Removing it (eTable S-REC1) lowered five-year v3 cumulative recurrence from 2.1% to 1.6% (HR+/HER2−), 3.4% to 2.7% (HER2+) and 4.2% to 3.4% (TNBC), whereas v4 changed less (HR+/HER2−, 8.9% to 8.5%) and the nodal association did not weaken (subdistribution hazard ratio 3.29 versus 2.85). Absolute v3 recurrence rates should therefore be read as proxy estimates that depend on this signal; the ordering by subtype and the nodal association were maintained. The v3–v4 range is a sensitivity bracket, not a statistically validated interval containing true recurrence. Causal inference is not possible: hazard ratios describe associations that may reflect confounding by indication, access, or comorbidity burden. Generalizability to non-US settings, specialty centers, or metastatic cohorts is unknown. Under the data provider's de-identification practice (main text Section 2.7), patients aged 80 or older are captured in an age group of 80 years or older rather than by exact birth year. Age summaries for this group use the minimum possible age for that stratum (main text Table 1 footnote), and a sensitivity model adds a suppressed-birth-year indicator to confirm robustness of age-adjusted estimates (main text Section 3.5). The metastatic LOT in the RWD360® dataset includes only 8.2% of early-stage patients, a therapy-engaged subset enriched for progression; it is therefore reported as a comparator only, and the primary treatment-pattern estimates use the medication-defined cohort (Supplementary Section S7). That reconstruction used the structured RWD360® medication table. A claims-based medication source under-captured clinic-administered intravenous agents and was used only as a sensitivity analysis, under which all qualitative findings were preserved.

#### Future Directions

Immediate extensions include target trial emulation using the denominator framework as an eligibility scaffold, multimodal linkage with whole-exome BRCA data (~1,500 patients), extension to second-line treatment sequences, and classification-model development using the validated feature architecture. The modular, satellite-file design accommodates new data modalities without re-deriving core pipeline outputs.
